# Five Wearable Inertial Measurement Units Estimate Cumulative Internal Knee Load in Early Knee Osteoarthritis in Real Time

**DOI:** 10.64898/2026.12.09.26369822

**Authors:** Alessandro Castellaz, Bert-Jan F. van Beijnum, Frank J. Wouda

## Abstract

Knee loading, a modifiable factor in knee osteoarthritis (OA) progression, is currently measured only in laboratories. We estimated the knee contact forces of ten people with early knee OA during daily activities from five inertial sensors with a physics-based data processing pipeline, and compared them with an ambulatory reference. The estimate followed the reference waveform (median Pearson’s correlation coefficient 0.61–0.93). Using sensor-detected gait events, the stance-phase impulse agreed with the reference across activities (intraclass correlation 0.71–0.76) and captured within-person changes (Pearson’s correlation coefficient 0.78–0.81); the peak force did not (intraclass correlation 0.39–0.48). The impulse was as repeatable as the reference: its within-session minimal detectable change in walking was 0.11 BW·s (BW: body weight) from one trial of 20 gait cycles, below the 0.23 BW·s difference between early and established OA. In real time (0.35 s algorithmic latency), the pipeline matched the offline estimate. With the application’s short calibration, the root-mean-square error rose from 0.67 to 0.71 BW, and within-person changes were still captured (Pearson’s correlation coefficient 0.71). Five wearable sensors can estimate cumulative knee load in real time, with the stance impulse, not the peak force, as the measure to follow. Whether they detect progression must now be tested in a longitudinal study at home.

## I Introduction

Knee osteoarthritis (OA) has no disease-modifying treatment [1, 2], and joint loading is central to its progression [3, 4]: in medial knee OA, the knee adduction moment and its impulse predict radiographic progression and cartilage loss [5–7], the cumulative load distinguishes osteoarthritic from healthy knees [8], and both the magnitude and the frequency of loading relate to pain [9]. In walking, the knee contact-force impulse, the cumulative load per step, is higher in established OA (Kellgren-Lawrence grade 2 or higher) than in early OA (knee pain and structural changes on magnetic resonance imaging (MRI), with at most osteophytes on radiographs), whereas the peak force does not differ significantly [10]. Loading can be changed by weight loss [11] and gait retraining [12–14]; personalized retraining reduced pain and, in a secondary MRI outcome, slowed medial cartilage degeneration in a randomized trial [15]. Such interventions are most promising early in the disease [2], so the change that matters most is the progression from early to established OA.

Using loading clinically requires measuring it repeatedly in the same person and feeding it back during gait retraining; both are currently confined to the laboratory. The knee adduction moment needs motion capture and force plates, or machine-learning models trained on such data [16], and only indirectly reflects the medial contact force [17]. The knee contact force (KCF), measured in vivo only with instrumented implants [18, 19], can be estimated with musculoskeletal models [20, 21], but these, like the real-time pipelines that compute joint moments and muscle forces [22–24] or the KCF [25], need laboratory motion capture and force plates. Against instrumented implants, we showed that replacing optical motion capture with inertial measurement unit (IMU) orientations, simulated from the optical data with our SiMPLeSENSE pipeline, while keeping the force plates and electromyography (EMG), preserves the KCF estimate (median root-mean-square error (RMSE) 0.3–0.5 body weight (BW), Pearson correlation coefficient *r* ≈ 0.95) [26]; the ground reaction force is what a wearable estimate must still replace.

IMUs are small and can be used at home. Full-body inertial motion capture (17 IMUs) with an estimated ground reaction force (GRF) can drive musculoskeletal models [27, 28] and estimate the KCF in stair ascent and descent and sit-to-stand [29] and, in knee OA, in walking [30]; optimal control can reconstruct gait kinetics from seven IMUs with a planar model [31]; and machine-learning models map wearable signals to joint moments [16] but may generalize poorly [32, 33]. We previously estimated the GRF of daily activities from three IMUs and pressure insoles with a virtual pivot point [34] and the KCF of healthy adults from five IMUs [35]. Most of this work used full-body suits, healthy people or walking only, and reported group-level accuracy of the curve or its peak. For monitoring, the questions are which load measures a wearable estimate captures, in which activities, and whether it detects a change in the same person.

Here we estimated the KCF of the affected knee of ten people with early knee OA from five IMUs (pelvis, both thighs and both shanks) and body height and mass, with a physics-based data processing pipeline and no training data. The participants performed the Timed Up and Go, walking between rooms with household tasks, stair ascent and descent, and treadmill walking in a home-like environment, which optical motion capture and force plates cannot cover, so the reference was wearable too: motion capture with eight IMUs, instrumented force shoes and EMG, solved with the same musculoskeletal model and rapid muscle redundancy (RMR) solver as the estimate. We evaluated an offline scenario, with the whole recording and a calibration from quiet standing, bows and a straight walk, and a real-time scenario, with only past data, a fixed algorithmic latency and either the same calibration or the application’s short calibration. In both, we investigated whether the estimate can monitor a person’s internal knee load: whether it captures the cumulative load per step (the stance impulse) or the peak, and whether it detects a change within a person as small as the difference between early and established OA.

## II Methods

Fig. 1 gives an overview of the methods. Section II-A describes the participants and the measurement protocol, Section II-B the instrumentation and Section II-C the reference. Section II-D explains the IMU-based estimate, Section II-E the computation of the KCF and Section II-F the segmentation into cycles and the load measures. Section II-G presents the statistical analysis and Section II-H the real-time implementation. All analyses were performed in Python 3.11 with OpenSim 4.5.2. The dataset is available from the corresponding author upon reasonable request, and the <u>code</u>, including the LoaDSense application, is openly available.

**Fig. 1.**
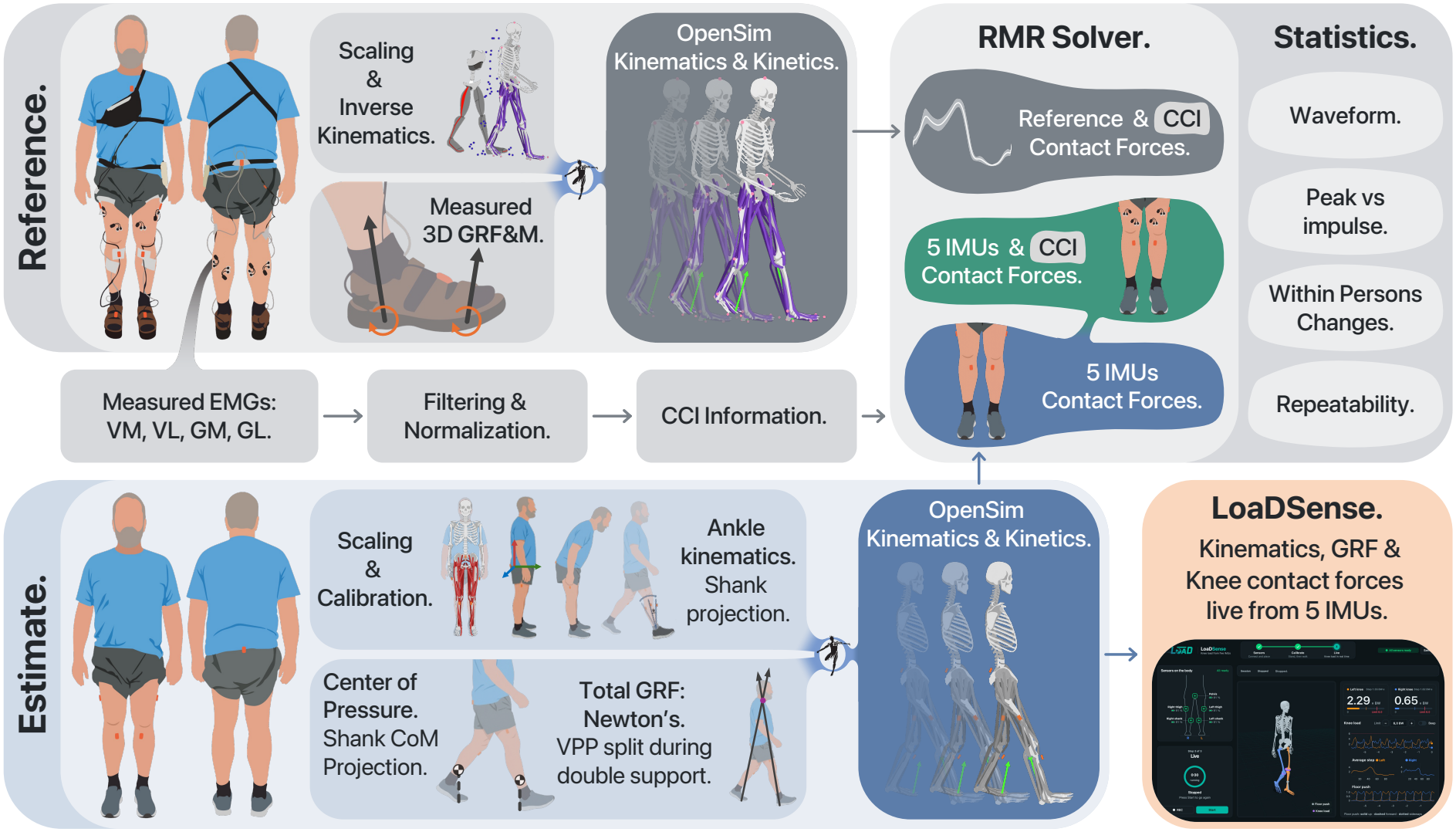
Overview of the methods. Reference: eight-IMU inertial motion capture (Xsens MVN Link) tracked with OpenSim inverse kinematics on a hand-scaled model, and ground reaction forces and moments (GRF&M) from instrumented force shoes. Estimate: five IMUs (pelvis, thighs, shanks) with height-based scaling, a short sensor-to-segment calibration, shank-based ankle kinematics and center of pressure (CoP), and the total ground reaction force from Newton’s second law, split between the feet with a virtual pivot point (VPP). EMG: the vastus lateralis and gastrocnemius medialis of the affected knee gave the co-contraction index (CCI). RMR solver: knee contact force for the reference (with CCI), 5 IMUs & CCI, and 5 IMUs (minimum activation, no EMG). Statistics: waveform, peak versus impulse, within-person changes and repeatability. Real-time app: the 5 IMUs condition computed live with 0.35 s algorithmic latency.

### II-A Participants and Protocol

Ten people with early knee OA from the LoaD cohort participated (Table 1). LoaD is a prospective cohort study at Erasmus MC, Rotterdam, The Netherlands, that follows physically active people (running, cycling, tennis or hiking) with early knee OA for 24 months, recruited through Dutch sports organizations [36]. Its participants are 45–65 years old at inclusion (58.6 ± 5.6 years at our measurement session), meet the National Institute for Health and Care Excellence (NICE) criteria for clinical knee OA and have nontraumatic knee pain for at least 3 months that started no more than 24 months earlier; the full inclusion and exclusion criteria are given in the protocol [36]. The affected knee was the cohort’s index knee, the most affected or most painful knee in the previous month; we report results for this knee. The study was approved by the Medical Research Ethics Committee of Erasmus MC (MEC-2022-0420, 14 September 2022) and followed the Declaration of Helsinki; all participants gave written informed consent.

**Table 1.** Participant Characteristics.

| Participant | Sex | Height<sup>a</sup><br>(m) | Mass<br>(kg) | Affected<br>knee | Speed<sup>b</sup><br>(km/h) |
|---|---|---|---|---|---|
| S01 | F | 1.67 | 72.3 | R | 3.0 |
| S02 | M | 1.78 | 71.9 | R | 4.0 |
| S03 | M | 1.77 | 79.7 | L | 4.0 |
| S04 | M | 1.88 | 127.6 | L | 4.0 |
| S05 | M | 1.80 | 128.1 | R | 4.0 |
| S06 | F | 1.66 | 65.4 | L | 5.0 |
| S07 | F | 1.77 | 86.9 | R | 4.0 |
| S08 | M | 1.88 | 92.6 | R | 3.5 |
| S09 | F | 1.76 | 86.2 | L | 4.5 |
| S10 | F | 1.68 | 79.5 | R | 4.0 |
| Mean ± SD | 5 M/5 F | 1.76±0.08 | 89.0±22.0 | 6 R/4 L | 4.0±0.5 |

All participants had early knee OA. SD: standard deviation.
<sup>a</sup>Subject height. <sup>b</sup>Self-selected treadmill walking speed.

Each participant completed one measurement session (recordings of 22–31 min) in the eHealth House of the University of Twente, a home-like environment (Fig. 2). It started with a calibration block (quiet standing, bows, leg movements and a short straight walk), followed by four activities in a fixed order: the Timed Up and Go (TUG; three trials), free walking along a route through the rooms with starts, stops, turns and four household tasks (FW; three trials), one stair ascent and descent with a level step on either side (SAD; three trials), and treadmill walking (TW; two trials each at 1.5 km/h, 2.5 km/h and a self-selected speed, 4.0 ± 0.5 km/h, range 3.0–5.0; Table 1), 150 trials in total.

**Fig. 2.**
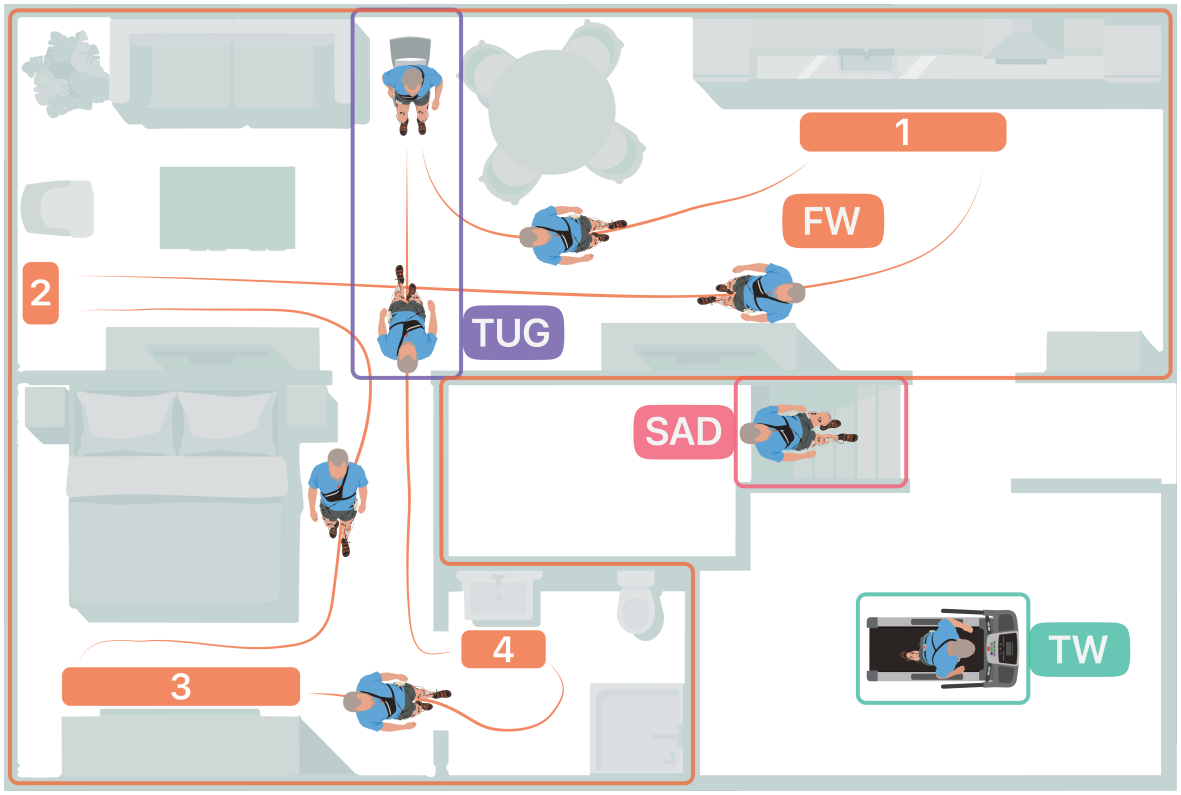
Measurement protocol. Layout of the measurement environment, the eHealth House of the University of Twente, with the four activities: Timed Up and Go from a chair (TUG, purple), free walking along a route through the rooms (FW, orange lines) with, in this order, moving objects in the kitchen (1), adjusting the curtains in the living room (2), opening and closing the wardrobe in the bedroom (3) and turning the bathroom tap on and off (4), stair ascent and descent (SAD, pink) and treadmill walking (TW, green). Participants wore the reference system (eight IMUs, instrumented force shoes and EMG) throughout; the five IMUs of the estimate (pelvis, both thighs and both shanks) were part of the same system.

### II-B Instrumentation

Participants wore an inertial motion capture system (Xsens MVN Link, Movella; eight wired IMUs on the pelvis, sternum, both thighs, both shanks and both feet, 240 Hz), instrumented force shoes (ForceShoe, Xsens Technologies; force and moment sensors, three axes each, under the heel and forefoot, 100 Hz) and surface EMG (Mini X, Cometa; 2000 Hz) on the vastus medialis and lateralis and the medial and lateral gastrocnemius of both legs, with maximal voluntary contractions of the vasti and single-leg heel raises for the gastrocnemii. We used the raw signals of five of the IMUs (pelvis, both thighs and both shanks) as the input of the 5-IMU estimate of the KCF. MVN reconstructs the body from the IMU data and outputs virtual markers: points on its body model that take the place of the markers of optical motion capture. The systems shared no trigger, so we synchronized them from the data (Supplementary Section S-II). Directions relative to the body are given in heading frames, whose *x* axis lies along the horizontal projection of a segment’s forward axis, *y* axis upward and *z* axis to the right.

### II-C Reference

We tracked the virtual markers of the MVN reconstruction, corrected for the shoe sole and vertical offsets, with OpenSim inverse kinematics [37, 38] on a full-body model [39] with the modifications of Lai *et al*. [40] and Uhlrich *et al*. [41], which we scaled by hand to each participant and gave the patellofemoral kinematics of Hagen *et al*. [42]. We rotated the force-shoe forces and moments into the ground frame, computed the center of pressure on the contact surface [43, 44], and low-pass filtered force and moment at 6 Hz, the cut-off of the kinematics [45]. We band-pass filtered, rectified and low-pass filtered the EMG [46], which gives the smoothed rectified EMG (SRE), and normalized each channel to the highest level reached in any activity or maximal contraction [47]. Supplementary Section S-II gives the processing details.

### II-D IMU-Based Estimate

The IMU-based estimate uses only the five IMUs and the participant’s height and mass; no signal from the reference system was used as its input. It extends our earlier five-IMU pipeline for healthy adults [35] and has three parts: a model scaled from height and mass with a sensor-to-segment calibration, the kinematics, and the ground reaction forces, which enter the same RMR solver as the reference (Section II-E). Each IMU trial was trimmed and down-sampled to the time stamps of its reference trial (Supplementary Section S-III).

### II-D1 Model and Calibration

We scaled the full-body OpenSim model of Rajagopal *et al*. [39–42] (generic height 1.70 m) to each participant from height (femur and patella 0.245 *H*, tibia 0.246 *H* [48], other segments *H*/1.70 m) and body mass. We also scaled the maximum isometric muscle forces with the muscle volumes predicted from height and mass [49], and gave the scaled model the same patellofemoral kinematics as the reference [42].

We calibrated the sensors to the body segments [50] from the calibration block at the start of the session only: quiet standing placed each sensor on its segment with OpenSense [51], the bows gave the mediolateral axis of the pelvis, and the straight steps gave the common knee flexion axis of the thigh and shank sensors, fitted with the method of Seel *et al*. [50] under a hinge-joint constraint that is not affected by magnetic disturbances. The knee-angle offset was set so that the median forward lean of the shank at mid-stance was 7^°^, the normative ankle dorsiflexion [52] (details in Supplementary Section S-III).

### II-D2 Kinematics

We used the sensor orientations computed by the Xsens sensor fusion from the accelerometers, gyroscopes and magnetometers, the accelerations of the five IMUs, the angular velocities of the shank IMUs and the free acceleration (acceleration without gravity) of the pelvis IMU. We low-pass filtered these signals at 15 Hz (fourth-order zero-phase Butterworth) and down-sampled them from 240 Hz to the 120 Hz time base of the reference trial. To remove magnetic heading drift, we aligned the mean heading of each leg sensor relative to the pelvis with its value during quiet standing. We obtained the pelvis, hip and knee angles with OpenSense inverse kinematics [51]. We obtained the pelvis translations by double integration of the pelvis acceleration with a 0.3 Hz high-pass filter. This filter keeps the oscillation of the pelvis about its path but removes the walking progression, so the model walks in place.

No sensor was on the foot, so we estimated the ankle angle from the shank. When the foot is flat on the ground, the ankle angle equals the forward lean of the shank, which we therefore used as the ankle angle in foot flat. Outside foot flat, we used a heel- and forefoot-rocker model after Perry and Burnfield [53], low-pass filtered at 8 Hz and limited to ±50^°^ (accuracy against the reference in Supplementary Section S-III).

### II-D3 Ground Reaction Forces

We computed the total GRF from Newton’s second law of motion, as in the whole-body approach of Karatsidis *et al*. [27], applied here to the segments that carry a sensor [35],

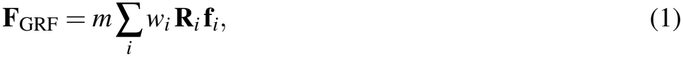

where *m* is the body mass, **f**_*i*_ the specific force measured by IMU *i*, **R**_*i*_ its orientation in the ground frame, and *w*_*i*_ the mass fraction of its segment (Dempster’s values [52]: pelvis with head, arms and trunk 0.678, each thigh 0.100, each shank with foot 0.061), smoothed with moving averages. We detected foot contact from the sagittal angular velocity of each shank: a mid-swing peak above 100^°^/s marks a swing, and the foot is in contact outside the swings (Supplementary Section S-III). We placed the center of pressure (CoP) of each foot in contact at the vertical projection of the shank center of mass, adapting the anteroposterior CoP model of van Middelaar and Reenalda for running [54] and extending it to the mediolateral direction, in the foot’s heading frame,

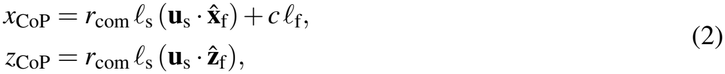

with *x* anterior-posterior from the heel (clamped to the foot), *z* mediolateral, 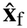 and 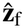 the forward and rightward unit vectors of the foot’s heading frame, **u**_s_ the unit vector along the shank as measured by its IMU (before the knee-zero offset), *r*_com_ = 0.57 the relative position of the shank center of mass from the ankle [52], *ℓ*_s_ = 0.246 *H* and *ℓ*_f_ = 0.152 *H* the shank and foot lengths [48], and *c* = 0.45 (dimensionless, a fraction of the foot length), the only constant of the estimate fitted by optimization (least squares to the reference CoP of the affected foot in free and treadmill walking; leave-one-participant-out 0.44–0.46). We chose the thresholds and smoothing windows of the estimate during development on the data of this study; Supplementary Table S1 lists all configuration parameters and their sources. In single support, we applied the whole force to the stance foot; in double support, we split it along the lines from each foot’s CoP to a virtual pivot point (VPP) [55] 0.5 *H* above the mid-hip point [34, 56],

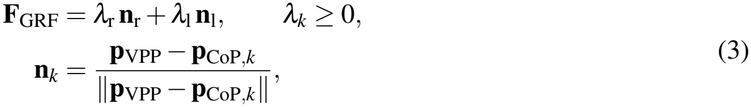

which we solved in the least-squares sense at every sample and smoothed afterwards. In the Timed Up and Go, a seat model shares the body weight between the seat and the feet while the hips are near their seated height; the pelvis height, which the IMUs do not measure, is set so that the foot in contact stays at floor level, with a separate rule on the stairs (stair rule; Supplementary Section S-III).

### II-E Knee Contact Force

We computed the KCF with the rapid muscle redundancy (RMR) solver [57], a static optimization solved sample by sample at 120 Hz with activation-dynamics constraints (activation and deactivation time constants 10 and 40 ms) and rigid tendons. Its inputs are the scaled model, the joint angles, low-pass filtered at 6 Hz (fourth-order zero-phase Butterworth), with their velocities and accelerations, and the GRF and CoP of both feet; in each sample, it finds the muscle activations whose forces, together with the GRF, reproduce the accelerations of the model (tolerances and convergence in Supplementary Section S-III).

We used two objectives. The minimum-activation objective minimizes the squared muscle activations and the squared controls of the reserve actuators, ideal joint torques that act only where the muscles fall short (Supplementary Section S-III). The CCI-informed objective [58] adds a term that makes the co-contraction of two muscles of the model match the co-contraction measured with EMG at the affected knee,

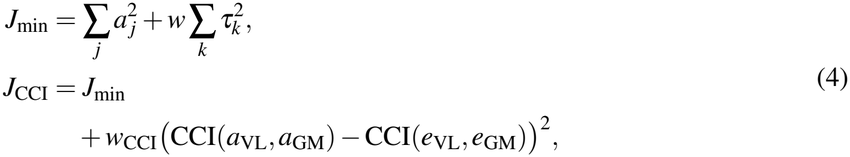

where *a* _*j*_ are the muscle activations, τ_*k*_ the controls of the reserve actuators of the hip, knee, patella, ankle, subtalar and metatarsophalangeal joints, with weight *w* = 10, *a*_VL_ and *a*_GM_ the activations of the model’s vastus lateralis (VL) and medial gastrocnemius (GM), *e*_VL_ and *e*_GM_ their measured counterparts (the normalized SRE of these muscles), *w*_CCI_ = 2, and

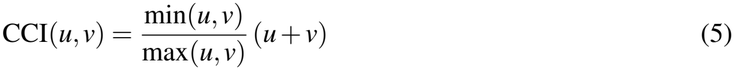

the co-contraction index of Rudolph *et al*. [59], which is large when both muscles are active at the same time and small when only one of them is active. We compared three conditions: the reference (reference inputs, CCI-informed objective); 5 IMUs & CCI (IMU inputs, the same measured CCI); and 5 IMUs (IMU inputs, minimum activation, no EMG). The outcome was the compressive force on the tibia along the long axis of the model’s tibia frame, in body weights (BW, body mass times 9.81 m/s^2^).

### II-F Segmentation and Load Measures

To compare the estimates cycle by cycle, we had to solve four tasks in each trial: detect the gait events and gait cycles, detect the sit-to-stand and turn phases of the Timed Up and Go, label each gait cycle with its activity, and pair each cycle of the IMU-based conditions with the same cycle of the reference. Below, cycles are the gait cycles together with the sit-to-stand and turn phases, the units over which we compared the estimates. For the two IMU-based conditions (5 IMUs & CCI and 5 IMUs), we solved the first three tasks from the five IMUs and the protocol only, with no input from the reference system. We used the reference system only to pair the cycles and to score the IMU-based detections. All conditions shared one time base per trial.

### II-F1 Gait Events and Cycles

Foot contact was the contact of the affected shank used for the GRF (Section II-D3). A normal stance phase lasts less than 1.4 s. A longer contact occurs when the contact detector merges small steps, as in shuffling and turning. We split such a contact into steps by marking a swing at every peak of the sagittal shank angular velocity above 60^°^/s, of either sign, and at every burst of the magnitude of the three-dimensional shank angular velocity above 80^°^/s, for as long as it stayed above 30% of the burst peak. Heel strike was the onset of a contact after at least 0.1 s without contact, and a gait cycle ran from one heel strike of the affected foot to the next (0.4–3 s). Toe-off was the end of the contact, searched from 0.15 s after the heel strike on. The RMR solver needs a few samples to settle at the start of a trial, because the activation bounds of each sample depend on the previous sample; we therefore did not analyze cycles that started within the first 0.25 s of a trial.

### II-F2 Phases, Labels, Pairing, and Exclusions

From the 5-IMU kinematics and the protocol, we detected the sit-to-stand and turn phases of the Timed Up and Go and labeled each free-walking gait cycle as steady walking or daily activity, each stair cycle as ascent or descent, and each treadmill cycle by its speed. We paired each IMU-detected cycle with the reference cycle found from the instrumented force shoes or the reference kinematics and compared each condition over its own window; the IMU labels agreed with independent reference labels in 93% of the free-walking and 79% of the stair cycles. Of 4210 IMU-detected cycles, 166 had no unique matching reference step or lay next to support that the force shoes do not measure, and 51 of the remaining 4044 (1.3%) were excluded for a non-converged RMR solver sample or a force spike, leaving 3993; the sit-to-stand comparisons include nine participants (26 of 30 phases). Supplementary Section S-IV gives the rules.

### II-F3 Load Measures

We time-normalized the curves to 101 points and computed, per cycle, the peak (BW), its timing and the impulse (force-time integral, BW·s). In gait cycles, the impulse covered the stance phase, from heel strike to toe-off as in [10]; in the sit-to-stand and turn, it covered the phase. In gait cycles, we also computed the loading-response (0%–30%) and push-off (30%–65%) peaks.

### II-G Statistics

We quantified waveform agreement per cycle by the RMSE and Pearson correlation against the reference, averaged per participant and activity, and over all activities with equal weight per activity; we also expressed the RMSE as a percentage of the participant’s mean reference peak in that activity. All tests were two-sided; we compared the two IMU-based conditions with paired Wilcoxon signed-rank tests, Holm-corrected (*p <* 0.05). We compared the peak and impulse on participant × activity means with Bland-Altman bias and limits of agreement [60] and the intraclass correlation coefficient (ICC), ICC(A,1), with 95% confidence intervals (CIs) [61, 62], which are too narrow when pooled over activities because each participant contributes up to ten means. We assessed classification with Cohen’s κ (Supplementary Section S-VIII) and sensitivity to change by the Pearson correlation coefficient *r* between the IMU-based and reference within-participant differences between every pair of activities, and the share with the same direction.

For repeatability, we used the trial means of the peak and impulse (three trials per activity, two per treadmill speed). We took the standard error of measurement (SEM) as the within-participant standard deviation of the trial means [63, 64], and the minimal detectable change (MDC) as

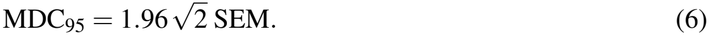

For an assessment that averages *n* cycles, we split the variance into between-trial and between-cycle components,

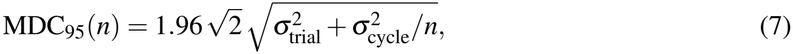

with 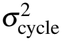 the pooled within-trial variance of the cycles and 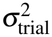 the within-participant variance of the trial means minus 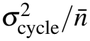, set to zero when negative. We obtained its 95% confidence band from 1000 bootstrap resamples of the participants. To find how much of the IMU error is a stable offset of each participant, we described, within each activity, the IMU-minus-reference difference of the trial means of participant *p* and trial *t* with a one-way random-effects model,

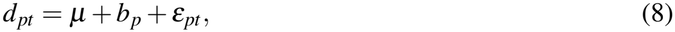

with µ the mean bias, *b*_*p*_ the participant’s offset (variance 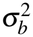) and ε_*pt*_ the variation between trials (variance 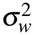). The stable offset is the share 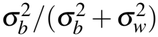, estimated by the method of moments for unbalanced groups and set to zero when negative; this part of the error cancels when a participant is compared with themselves in the same activity. For the pooled share (Section III-B), we first subtracted each activity’s mean bias, so that the share describes the participants’ own offsets, not the differences between activities.

### II-H Real-Time Implementation

The real-time pipeline keeps the offline algorithms, including the zero-phase filters, and outputs each sample a fixed algorithmic latency after it was measured (0.35 s in the application; a design parameter, not a processing time). As a fixed-lag smoother, it repeats every step that needs later data on a trailing window that ends at the newest sample, and it solves the same inverse-kinematics and RMR problems with faster solvers (Supplementary Section S-V; differences from the offline estimate in Supplementary Table S2). The application (LoaDSense) streams five wireless IMUs and calibrates from a standing pose and a short walk (Supplementary Section S-VII). We evaluated the pipeline by streaming the recorded trials with the final offline calibration (150 trials) and with the application’s own calibration (147 trials), compared the participants’ RMSE with Holm-corrected paired Wilcoxon signed-rank tests, and measured the effect of the algorithmic latency and the processing time per sample (Supplementary Sections S-V and S-VI).

## III Results

### III-A Waveform Agreement

Of the IMU-detected gait cycles and phases, 3993 were compared (Section II-F). The reference peak KCF (maximum over the cycle or phase, mean ± standard deviation (SD) of the participant means) was 3.73 ± 0.38 BW in steady walking, 3.97 ± 0.72 BW in sit-to-stand, 3.93 ± 0.48 BW and 4.67 ± 0.37 BW in stair ascent and descent, and 3.07–3.55 BW on the treadmill (Fig. 3); the reference stance impulse in steady walking was 1.79 ± 0.17 BW · s, close to the 1.61 ± 0.23 BW · s reported for early OA with a comparable model [10]. The IMU-based KCF followed the reference in every activity (Fig. 3; Supplementary Fig. S4). The median participant RMSE was 0.48–0.80 BW with and 0.51–0.84 BW without the CCI information (*r* = 0.61–0.93 and 0.61–0.92), and 0.65 and 0.67 BW over all activities (*r* = 0.84 for both), or 17 and 18% of the participant’s mean reference peak (13%–22% per activity).

**Fig. 3.**
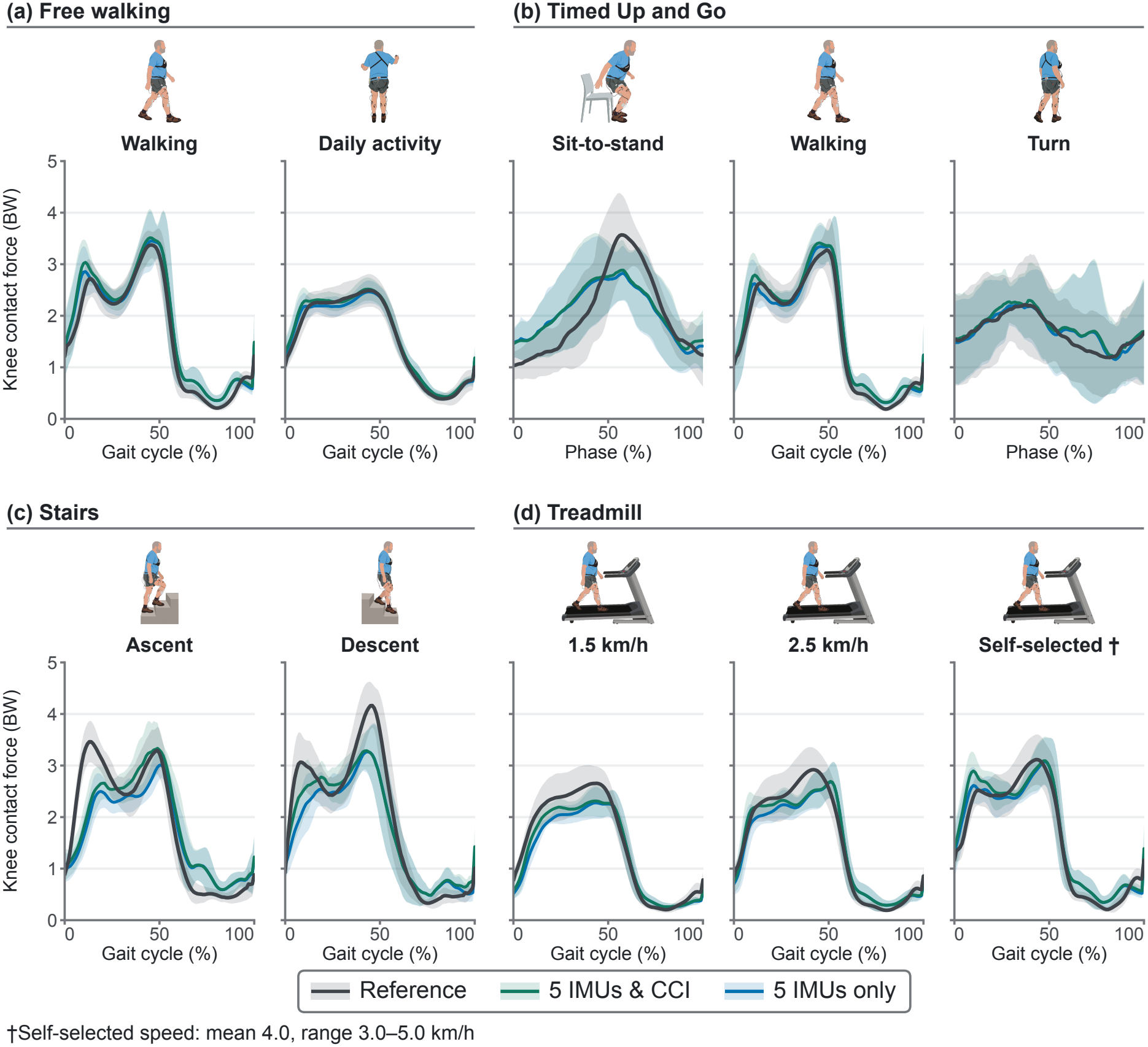
Knee contact force of the affected knee estimated from five IMUs, compared with the reference. (a) Free walking (steady walking and daily activity). (b) Timed Up and Go (sit-to-stand, walking, turn). (c) Stair ascent and descent. (d) Treadmill walking at 1.5 and 2.5 km/h and at self-selected speed (mean 4.0 km/h, range 3.0– 5.0). Reference (charcoal), 5 IMUs & CCI (green) and 5 IMUs only (blue; minimum activation). Gait cycles are time-normalized from heel strike to heel strike of the affected limb, sit-to-stand and turn to their duration; cycles were detected from the IMUs for the 5-IMU conditions and from the force shoes and reference kinematics for the reference. Lines: mean of participant means; bands: ±1 SD across participants; forces in body weights (BW).

Agreement was best in steady walking (treadmill 1.5 km/h: 0.48 BW, *r* = 0.92) and least in the sit-to-stand (0.80 and 0.84 BW, *r* = 0.61), whose onset the IMUs detected on average 0.09 s later than the reference (median 0.10 s). The CCI information did not change the RMSE (Holm-corrected Wilcoxon signed-rank tests, *n* = 10 participants, 9 in the sit-to-stand; all adjusted *p* ≥ 0.21) or *r* (at most +0.01, all adjusted *p* ≥ 0.06). The errors had a consistent structure (5 IMUs, mean ± SD over participants): in overground steady walking both peaks were overestimated (loading response +0.31 ± 0.54 BW, push-off +0.37 ± 0.53 BW), whereas the sit-to-stand peak (−0.56 ± 0.83 BW) and the stair peaks (ascent loading response −0.83 ± 0.39 BW, descent push-off −0.61 ± 0.36 BW) were underestimated; on the treadmill the peaks were within −0.40 to +0.12 BW.

### III-B Peak and Impulse: Agreement and Within-Participant Changes

Pooled over activities, the stance impulse agreed with the reference much better than the peak [Fig. 4(a) and (b)]: the ICC(A,1) was 0.76 [95% CI 0.67–0.84] against 0.48 [0.32–0.62] with the CCI information, and 0.71 [0.55–0.81] against 0.39 [0.21–0.54] without; the limits of agreement of the 5 IMUs estimate were −0.94 to 0.62 BW · s and −1.49 to 1.26 BW. The pooled bias (−0.16 BW · s and −0.12 BW) hid activity biases of different size and sign: the impulse was close to the reference in overground steady walking (+0.01 to +0.05 BW · s) and underestimated on the stairs (−0.38 to −0.60 BW · s). After removing each activity’s mean bias, much of the variance of the difference (60% for the impulse, 70% for the peak) was a stable offset of the participant in each activity rather than variation between trials [Fig. 4(a) and (b)]. Within one activity, the participants differed little, neither measure ranked them well, and peak-based classification was weak (κ ≤ 0.25; Supplementary Section S-VIII).

**Fig. 4.**
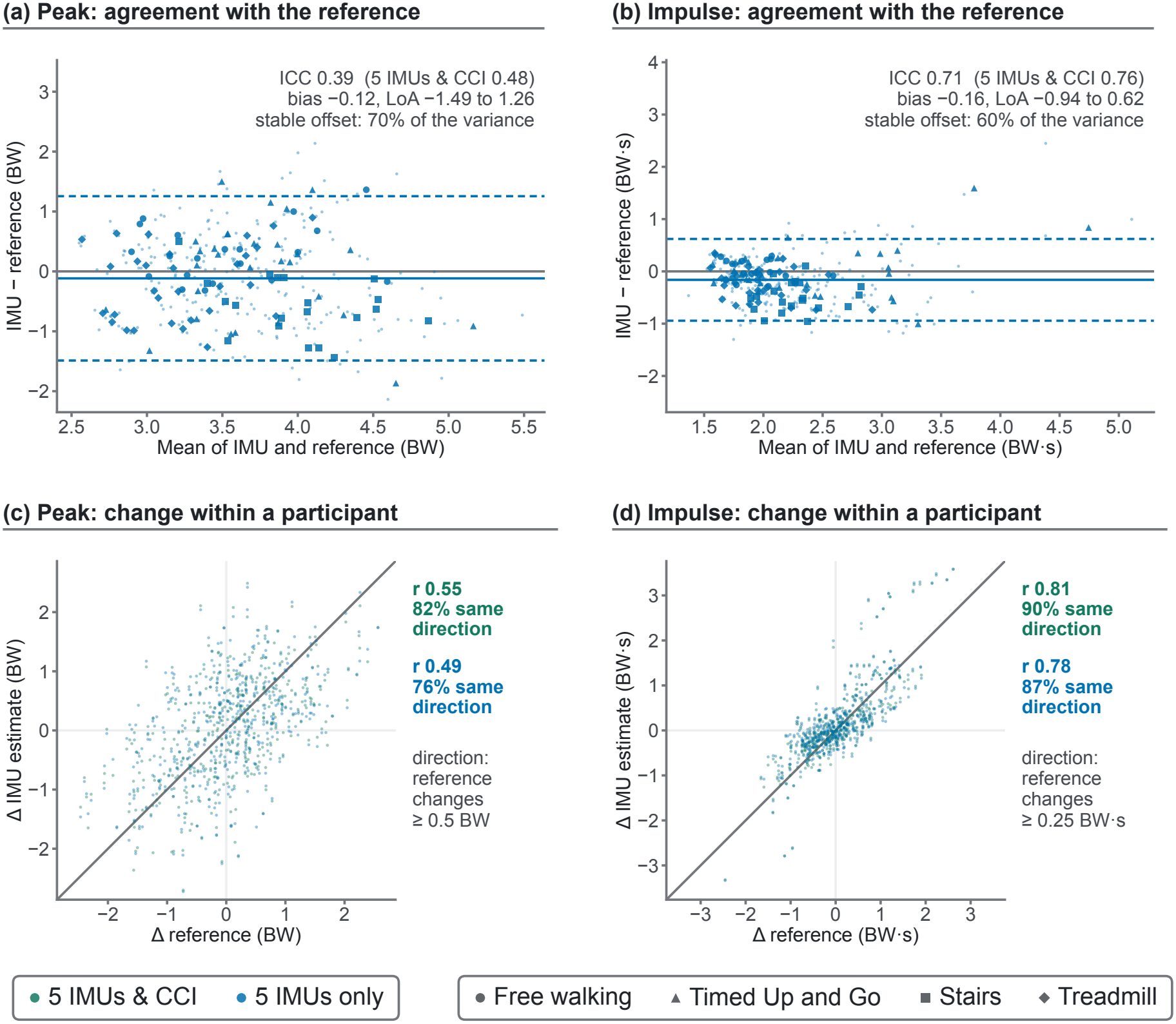
Which knee-load measure the IMU estimate captures: peak knee contact force (left; BW) and stance impulse (right; force-time integral over stance or task phase, BW · s) of the affected knee. (a) and (b) Bland-Altman plots of the 5 IMUs estimate against the reference: small dots, trial means; larger markers, participant × activity means (shape: activity); solid line, bias; dashed lines, 95% limits of agreement; ICC(A,1), two-way random-effects, absolute-agreement, single-measure intraclass correlation (5 IMUs & CCI in brackets); stable offset, share of the variance of the difference, after removing each activity’s mean bias, that lies between participant × activity groups. (c) and (d) Change between every pair of activities within each participant, IMU-based estimate against the reference, with the line of identity (green: 5 IMUs & CCI; blue: 5 IMUs only); *r*, Pearson correlation coefficient; direction, share of changes in the same direction as the reference, for reference changes of at least 0.5 BW (peak) or 0.25 BW·s (impulse).

Changes within a participant were captured [Fig. 4(c) and (d)]. Across the 441 pairs of activities within participants, the change in impulse correlated with the reference change (*r* = 0.81; 0.78 without CCI), and the direction was right in 90% (87%) of changes of at least 0.25 BW · s. For the peak, *r* was 0.55 (0.49), and the direction was right in 82% (76%) of changes of at least 0.5 BW.

### III-C Repeatability and Minimal Detectable Change

Across repeated trials, the IMU-based estimate was as repeatable as the reference [Supplementary Fig. S5(a) and (b)]. In steady walking, the minimal detectable change (MDC_95_) of the impulse was 0.10–0.11 BW · s (5.0%–6.1% of the mean) against 0.12 BW · s (6.5%) for the reference, and that of the peak 0.30–0.35 BW (7.3%–8.7%) against 0.32 BW (8.4%). Treadmill walking was similar (impulse 8.8%–33.9%, peak 4.7%–14.6%), whereas the sit-to-stand, turn and stairs, with one or two cycles per trial, had larger MDCs for all conditions (16%–55%); driven by these and the slowest treadmill speed, the MDC_95_ pooled over all activities was higher for the impulse (28.9%–29.5% of the mean; reference 26.3%) than for the peak (21.0%–21.3%; reference 18.8%). In free walking and on the treadmill, 68%–98% of the variance of the IMU-minus-reference difference was a stable participant offset [see (8)], which cancels when a participant is compared with themselves (the offset standard deviations are given in Supplementary Section S-VIII).

Averaging cycles reduced the MDC further (Fig. 5). For the walking impulse of the 5 IMUs estimate, it fell from 0.48 BW · s for one cycle to 0.11 BW · s (95% CI 0.09–0.14) for one trial of about 20 cycles (reference: 0.12 BW · s). The impulse is 0.23 BW · s higher in established than in early OA [10], the change that monitoring of our participants has to detect; the MDC of both IMU-based conditions was below this difference from five cycles on, and its upper confidence limit from eight (reference: from four and five cycles). The peak has no comparable threshold, because the walking peaks did not differ significantly between early and established OA [10]; Supplementary Section S-VIII gives the MDC of the peak and the values for 200 cycles.

**Fig. 5.**
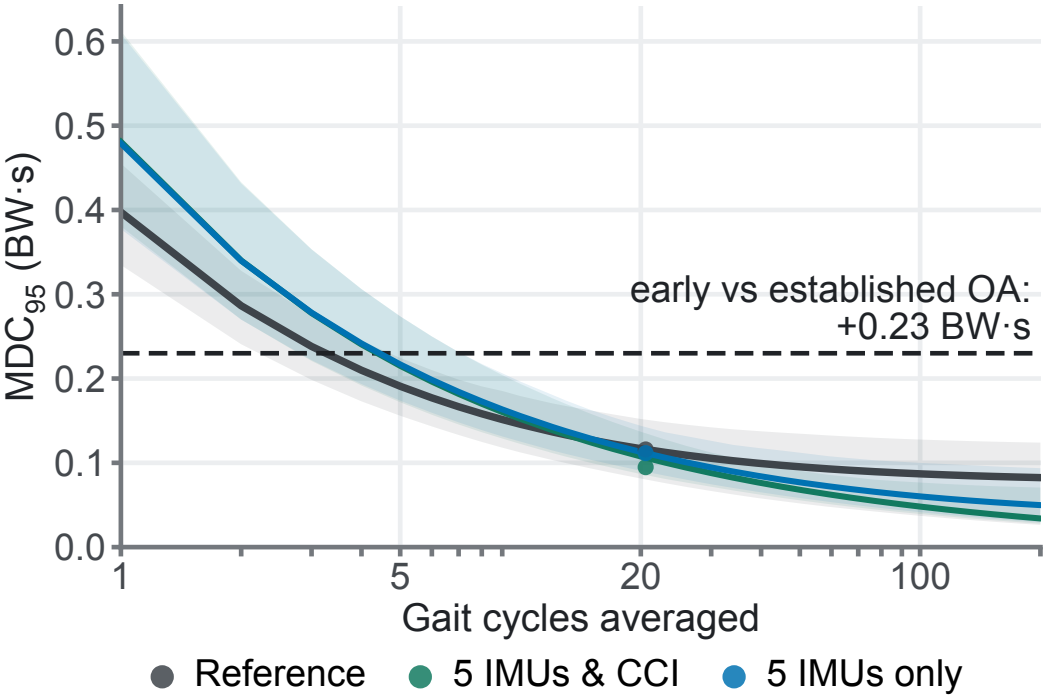
Minimal detectable change 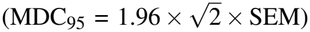 of the stance impulse of the affected knee in free walking against the number of gait cycles averaged per assessment, for the reference (gray), 5 IMUs & CCI (green) and 5 IMUs only (blue), from the variance components between trials and between cycles of one session; bands, 95% bootstrap confidence intervals over participants; dots, one trial as recorded (about 20 cycles); dashed line, difference in the walking contact-force impulse between established and early OA (0.23 BW · s) [10]. Peak and all activities: Supplementary Fig. S5.

### III-D Real-Time Performance

The causal pipeline (Section II-H) ran on one laptop core at a median of 3.9 ms per sample (95th percentile 4.5 ms), less than half the 8.3 ms sampling interval at 120 Hz [Fig. 6(a)]; with the RMR solver in a second process, as in the application, the KCF was identical, and each sample’s KCF was available 4.5 ms after its processing started. The estimated end-to-end latency, from a movement to the display of its force, was about 0.48 s. With the offline calibration, the real-time KCF of all 150 trials differed from the offline estimate by a median of 0.04–0.08 BW per activity (sit-to-stand 0.16 BW), and its RMSE against the reference was unchanged: 0.51–0.82 BW per activity against 0.51–0.80 BW offline (sit-to-stand 0.88 against 0.84 BW), and 0.68 against 0.67 BW over all activities, with no significant difference in any activity (Supplementary Fig. S6). With the application’s own calibration, the RMSE rose to 0.71 BW over all activities (0.67 BW on the same 147 trials with the offline calibration; Holm-adjusted *p* = 0.043, the only significant difference), by at most 0.11 BW in walking, on the treadmill and on the stairs (0.50–0.87 BW), by 0.13 BW in the turn (0.81 BW) and to 1.43 BW in the sit-to-stand, where the thigh-sensor axes found from only four calibration strides produced cross-talk from hip flexion into hip adduction and rotation. With this short calibration, the real-time estimate still captured within-person changes in impulse [*r* = 0.71, direction correct in 84%, against 0.79 and 88% with the offline calibration; Fig. 6(b)], and the MDC of its walking impulse matched the offline estimate [one trial 0.11 BW · s; Fig. 6(c)]. The error was stable from an algorithmic latency of 0.35 s upward and degraded below 0.25 s [Fig. 6(d)]. Supplementary Section S-V gives all real-time results.

**Fig. 6.**
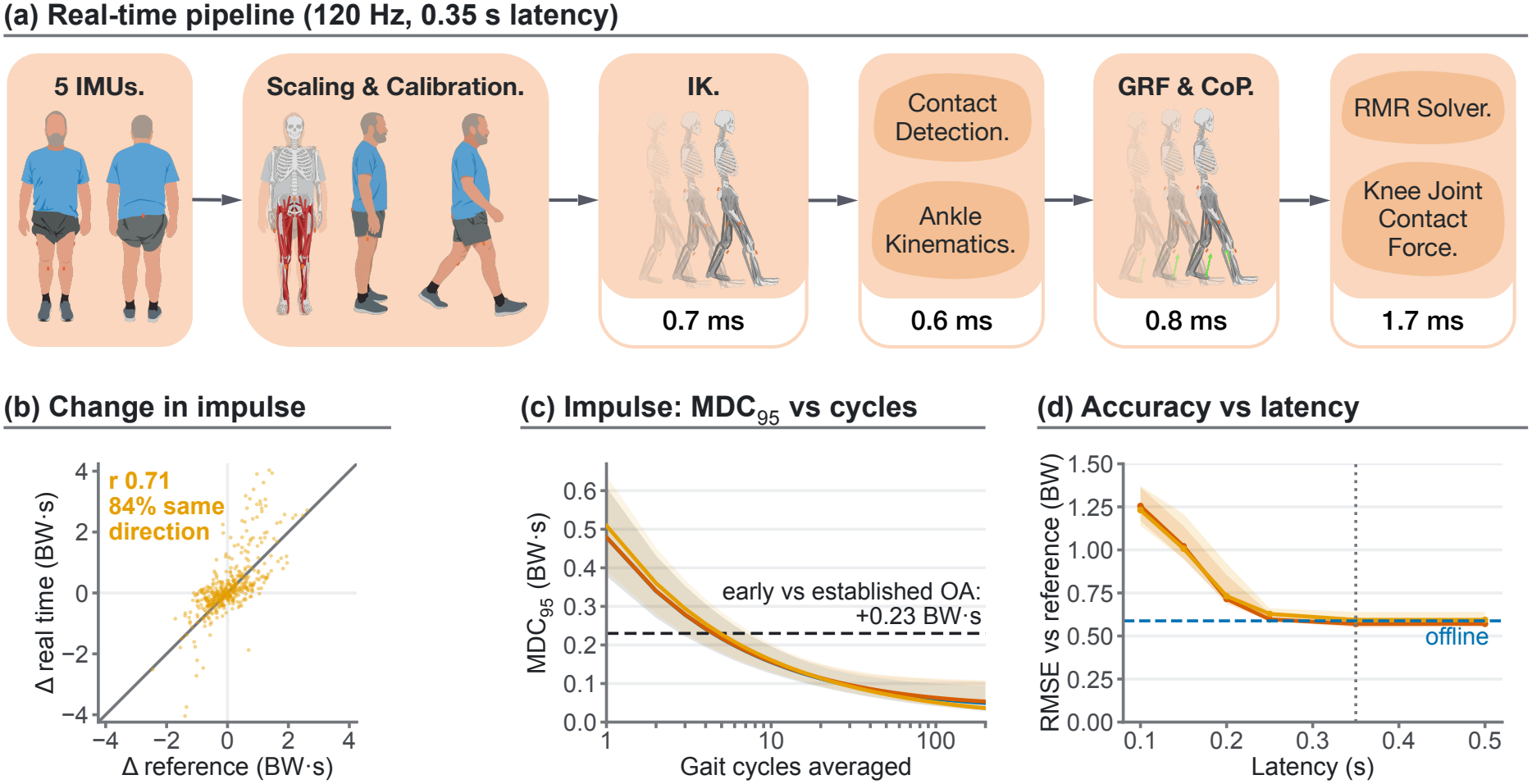
Real-time implementation and its accuracy. (a) Processing stages of the causal 5-IMU estimate, computed for every sample at 120 Hz and output with a 0.35 s algorithmic latency (one CPU core, Python; replay of free walking; median 3.9 ms of the 8.3 ms sampling interval); scaling and calibration run once, before streaming. (b) Change in the stance impulse between every pair of activities within each participant, real time with the application’s own calibration against the reference; *r* and direction as in Fig. 4. (c) MDC_95_ of the free-walking stance impulse against the number of gait cycles averaged, for the real-time estimate with the offline calibration (vermilion) and the application’s calibration (amber) and for the offline estimate (blue); bands, 95% bootstrap confidence intervals over participants; dashed line, difference in impulse between established and early OA [10]. (d) Median RMSE (band: interquartile range across participants) of the real-time knee contact force at algorithmic latencies of 0.10–0.50 s with both calibrations, first free-walking trial of each participant (2.25–20 s); dashed line, offline estimate; dotted line, the application’s 0.35 s. Accuracy per activity: Supplementary Fig. S6.

## IV Discussion

Five IMUs and a physics-based musculoskeletal pipeline reproduced the knee contact force waveform of people with early knee OA across daily activities, in real time, and captured the cumulative load per step, the measure that matters for monitoring over time, but not the peak.

Our errors are of the same order as those of other IMU-based estimates of the KCF, which used more sensors and optical references. With 17 IMUs, Konrath *et al*. found an RMSE of 0.89 and 0.9 BW in stair ascent and descent and 0.4 BW in sit-to-stand in eight healthy older adults [29] (ours: 0.77, 0.80 and 0.84 BW); in five people with Kellgren-Lawrence grade 3–4 knee OA walking overground, 17 IMUs gave an RMSE of 0.40 BW, peak differences of 0.24 and 0.19 BW and an impulse difference of 0.31 BW · s [30] (ours in steady walking: 0.52 BW; 0.47 and 0.50 BW; 0.16 BW · s); and our earlier five-IMU pipeline reached 1.06 BW in three healthy adults [35]. With five IMUs, the waveform error was thus larger than with full-body suits in walking and sit-to-stand and similar on the stairs, whereas the impulse agreed more closely. These comparisons are only indicative, because the cohorts, activities, references and number of cycles averaged differ, and none of these studies assessed within-person changes or repeatability.

Three factors explain the weak peak agreement. First, the peak depends on the ground reaction force at a few instants, the loading response and push-off, where the estimate is least constrained: the force is split in double support along lines to a virtual pivot point [34, 55, 56], contact detection from the shank places heel strike about 3% of stance late and toe-off about 5% early, and in stair ascent the virtual pivot point kept the weight on the trailing foot too long. The impulse integrates over stance, where Newton’s law constrains the total force and these local errors average out. Second, the participants’ steady-walking peaks differed by only about 0.4 BW (between-participant standard deviation), much less than the limits of agreement, so a low ICC reflects the homogeneous cohort as well as the method. Third, the bias depended on the activity, so pooling activities mixes errors of opposite sign. Better contact detection or a foot sensor could address these limitations of the GRF estimate.

Our participants had early OA, so a monitoring system must detect the change in loading as the disease progresses toward established OA, or the effect of an intervention that slows it. The impulse is the measure that differed between these stages: with a comparable musculoskeletal model, the walking contact-force impulse over stance was 1.64, 1.61 and 1.84 BW · s in controls, early and established OA, 0.23 BW · s higher in established than in early OA, whereas neither walking peak differed significantly (4.12 against 4.49 BW and 3.64 against 3.72 BW) [10]. This value comes from a single cross-sectional study, with group standard deviations of the same size (0.23–0.32 BW · s) and legs as the unit of analysis, whose authors interpreted the higher load as a consequence of structural degeneration rather than a cause of early progression; we found no other comparison of the total contact-force impulse between these stages. Likewise, the adduction-moment impulse distinguishes radiographic grades better than its peak [65] and predicts the loss of medial tibial cartilage volume over one year where the peak does not [6]. The MDC of the IMU-based impulse was below 0.23 BW · s from five gait cycles on and about half of it for one trial of about 20 cycles, so, as far as within-session repeatability shows, a change of this size would be detectable in one person from a short walk. Interventions act on a similar scale: after 18 months, intensive dietary weight loss lowered the peak knee compressive force in walking by about 200 N relative to exercise alone, a difference that largely disappears when normalized to body weight [66]; gait retraining lowered the first peak of the adduction moment by 20% [13], and personalized retraining slowed medial cartilage change [15]. Whether such effects are detectable in the contact-force impulse remains to be tested. The cumulative load is the impulse per step times the number of steps [8], and wearables already count steps in daily life.

On one laptop core, the pipeline ran within the sampling interval and was as accurate as offline. Previous real-time KCF biofeedback used an EMG-driven model fed by laboratory motion capture and force plates [25]; other real-time systems computed joint moments and muscle forces from the same laboratory inputs [22, 24] or the medial KCF from EMG alone [67], and IMU-based real-time systems estimated kinematics [68]. An end-to-end latency of about half a second is too long to correct a step while it happens, but adequate for feedback after each step or walk and for load alerts; it cannot be shortened much, because toe-off is known only after it has occurred and the error rose steeply below 0.25 s. The application’s short calibration failed only in deep hip flexion.

### IV-A Limitations and Future Work

The reference had to be wearable, because optical motion capture and force plates cannot follow a person through a home, so its outputs were themselves estimates, from eight-IMU motion capture and force shoes validated against force plates [43, 44] that do not measure contacts with the chair or handrail. Its walking peaks (about 3.7 BW) exceed the in vivo values from instrumented implants (about 2.3–2.7 BW [18, 19]), as is common for musculoskeletal estimates, although the same modeling approach agreed with instrumented-implant measurements (median RMSE 0.3–0.5 BW, *r* ≈ 0.95) [26]; the comparison therefore shows the error of replacing the laboratory inputs with five IMUs. The model gives the total tibiofemoral force, whereas some gait modifications mainly shift the load between compartments [69, 70]. We developed the pipeline on this data set, fitting the CoP offset (leave-one-participant-out 0.44– 0.46 of foot length) and choosing its thresholds on these data (Supplementary Table S1), so the agreement may be optimistic for new participants. Ten physically active participants with early OA, measured in one session, cannot show whether the results generalize, and give only a within-session lower bound of the MDC. Our within-person changes were between activities, in which the bias of the IMU estimate also changed, so the MDC shows that a change of the size of the 0.23 BW · s stage difference exceeds the measurement noise, not that the estimate follows it; that threshold, from a different cohort, model and protocol [10], serves only as the size of a relevant change. Finally, the real-time evaluation replayed recorded data, and the end-to-end latency was estimated, not measured.

Future work must measure the test-retest (between-session) reliability with re-attached sensors held by a knee brace, and show in a study that changes the load at a constant speed, for example with a weighted vest or gait retraining, that the estimate follows a real change. The configuration parameters need testing on independent data, in a larger and more diverse cohort that includes established OA, and the application needs a live test with a simultaneous reference, including a calibration with a sit-to-stand. Whether the system detects the progression from early to established OA must then be tested longitudinally.

## V Conclusion

Five IMUs on the pelvis, thighs and shanks estimated the knee contact force waveform of people with early knee OA across daily activities (median RMSE 0.51–0.84 BW without EMG). The stance impulse agreed with the reference across activities (ICC 0.71–0.76), captured within-person changes (*r* = 0.78– 0.81) and was as repeatable as the reference, with a within-session MDC in walking (0.11 BW · s) below the 0.23 BW · s difference between early and established OA; the peak force was not captured accurately (ICC 0.39–0.48). In real time, the estimate matched the offline estimate. Five IMUs are therefore a candidate for repeated monitoring of the cumulative knee load, once test-retest reliability has been confirmed, and then for load feedback during gait retraining.

## Data Availability

All data produced in the present study are available upon reasonable request to the authors

https://gitlab.utwente.nl/bss_development/bss_public/movement-science/loadsense

## Data and Code Availability

The data of this study (raw IMU, force-shoe and EMG recordings, scaled models, and the inputs and outputs of the reference and IMU-based pipelines) are pseudonymized and are available from the corresponding author upon reasonable request. The reference and IMU-based pipelines, the analysis scripts and the real-time application (LoaDSense) are openly available at https://gitlab.utwente.nl/bss_development/bss_public/movement-science/loadsense.

## Acknowledgments

The authors thank R. Spek for help with the data collection, Work Package 1 (WP1) of the LoaD project for the recruitment of the participants, and the participants for their time and participation in the experiment. Claude (Anthropic) was used to refine the text and the code; the authors reviewed all AI-assisted content and take full responsibility for it.

## References

[1] D. J. Hunter and S. Bierma-Zeinstra. Osteoarthritis. Lancet, 393(10182):1745–1759, April 2019. doi: 10.1016/S0140-6736(19)30417-9.

[2] A. Mahmoudian, L. S. Lohmander, A. Mobasheri, M. Englund, and F. P. Luyten. Early-stage symptomatic osteoarthritis of the knee — Time for action. Nat. Rev. Rheumatol., 17(10):621–632, October 2021. doi: 10.1038/s41584-021-00673-4.

[3] D. T. Felson. Osteoarthritis as a disease of mechanics. Osteoarthritis Cartilage, 21(1):10–15, January 2013. doi: 10.1016/j.joca.2012.09.012.

[4] T. P. Andriacchi and A. Mündermann. The role of ambulatory mechanics in the initiation and progression of knee osteoarthritis. Curr. Opin. Rheumatol., 18(5):514–518, September 2006. doi: 10.1097/01.bor.0000240365.16842.4e.

[5] T. Miyazaki, M. Wada, H. Kawahara, M. Sato, H. Baba, and S. Shimada. Dynamic load at baseline can predict radiographic disease progression in medial compartment knee osteoarthritis. Ann. Rheum. Dis., 61(7):617–622, July 2002. doi: 10.1136/ard.61.7.617.

[6] K. L. Bennell, K. A. Bowles, Y. Wang, F. Cicuttini, M. Davies-Tuck, and R. S. Hinman. Higher dynamic medial knee load predicts greater cartilage loss over 12 months in medial knee osteoarthritis. Ann. Rheum. Dis., 70(10):1770–1774, October 2011. doi: 10.1136/ard.2010.147082.

[7] E. F. Chehab, J. Favre, J. C. Erhart-Hledik, and T. P. Andriacchi. Baseline knee adduction and flexion moments during walking are both associated with 5 year cartilage changes in patients with medial knee osteoarthritis. Osteoarthritis Cartilage, 22(11):1833–1839, November 2014. doi: 10.1016/j.joca.2014.08.009.

[8] M. R. Maly, S. M. Robbins, P. W. Stratford, T. B. Birmingham, and J. P. Callaghan. Cumulative knee adductor load distinguishes between healthy and osteoarthritic knees — A proof of principle study. Gait Posture, 37(3):397–401, March 2013. doi: 10.1016/j.gaitpost.2012.08.013.

[9] S. M. Robbins, T. B. Birmingham, J. P. Callaghan, G. R. Jones, B. M. Chesworth, and M. R. Maly. Association of pain with frequency and magnitude of knee loading in knee osteoarthritis. Arthritis Care Res., 63(7):991–997, July 2011. doi: 10.1002/acr.20476.

[10] S. Meireles, F. De Groote, N. D. Reeves, S. Verschueren, C. Maganaris, F. Luyten, and I. Jonkers. Knee contact forces are not altered in early knee osteoarthritis. Gait Posture, 45:115–120, March 2016. doi: 10.1016/j.gaitpost.2016.01.016.

[11] S. P. Messier, D. J. Gutekunst, C. Davis, and P. DeVita. Weight loss reduces knee-joint loads in overweight and obese older adults with knee osteoarthritis. Arthritis Rheum., 52(7):2026–2032, July 2005. doi: 10.1002/art.21139.

[12] P. B. Shull, R. Shultz, A. Silder, J. L. Dragoo, T. F. Besier, M. R. Cutkosky, and S. L. Delp. Toein gait reduces the first peak knee adduction moment in patients with medial compartment knee osteoarthritis. J. Biomech., 46(1):122–128, January 2013. doi: 10.1016/j.jbiomech.2012.10.019.

[13] P. B. Shull, A. Silder, R. Shultz, J. L. Dragoo, T. F. Besier, S. L. Delp, and M. R. Cutkosky. Six-week gait retraining program reduces knee adduction moment, reduces pain, and improves function for individuals with medial compartment knee osteoarthritis. J. Orthop. Res., 31(7):1020–1025, July 2013. doi: 10.1002/jor.22340.

[14] R. Richards, J. C. van den Noort, J. Dekker, and J. Harlaar. Gait retraining with real-time biofeedback to reduce knee adduction moment: Systematic review of effects and methods used. Arch. Phys. Med. Rehabil., 98(1):137–150, January 2017. doi: 10.1016/j.apmr.2016.07.006.

[15] S. D. Uhlrich, V. Mazzoli, A. Silder, A. K. Finlay, F. Kogan, G. E. Gold, S. L. Delp, G. S. Beaupre, and J. A. Kolesar. Personalised gait retraining for medial compartment knee osteoarthritis: A randomised controlled trial. Lancet Rheumatol., 7(10):e708–e718, October 2025. doi: 10.1016/S2665-9913(25)00151-1.

[16] B. J. Stetter, F. C. Krafft, S. Ringhof, T. Stein, and S. Sell. A machine learning and wearable sensor based approach to estimate external knee flexion and adduction moments during various locomotion tasks. Front. Bioeng. Biotechnol., 8, January 2020. doi: 10.3389/fbioe.2020.00009. Art. no. 9.

[17] J. P. Walter, D. D. D’Lima, C. W. Colwell, and B. J. Fregly. Decreased knee adduction moment does not guarantee decreased medial contact force during gait. J. Orthop. Res., 28(10):1348–1354, October 2010. doi: 10.1002/jor.21142.

[18] I. Kutzner, B. Heinlein, F. Graichen, A. Bender, A. Rohlmann, A. Halder, A. Beier, and G. Bergmann. Loading of the knee joint during activities of daily living measured in vivo in five subjects. J. Biomech., 43(11):2164–2173, August 2010. doi: 10.1016/j.jbiomech.2010.03.046.

[19] G. Bergmann, A. Bender, F. Graichen, J. Dymke, A. Rohlmann, A. Trepczynski, M. O. Heller, and I. Kutzner. Standardized loads acting in knee implants. PLoS One, 9(1), January 2014. doi: 10.1371/journal.pone.0086035. Art. no. e86035.

[20] B. J. Fregly, T. F. Besier, D. G. Lloyd, S. L. Delp, S. A. Banks, M. G. Pandy, and D. D. D’Lima. Grand challenge competition to predict in vivo knee loads. J. Orthop. Res., 30(4):503–513, April 2012. doi: 10.1002/jor.22023.

[21] C. R. Winby, D. G. Lloyd, T. F. Besier, and T. B. Kirk. Muscle and external load contribution to knee joint contact loads during normal gait. J. Biomech., 42(14):2294–2300, October 2009. doi: 10.1016/j.jbiomech.2009.06.019.

[22] A. J. van den Bogert, T. Geijtenbeek, O. Even-Zohar, F. Steenbrink, and E. C. Hardin. A real-time system for biomechanical analysis of human movement and muscle function. Med. Biol. Eng. Comput., 51(10):1069–1077, October 2013. doi: 10.1007/s11517-013-1076-z.

[23] C. Pizzolato, M. Reggiani, L. Modenese, and D. G. Lloyd. Real-time inverse kinematics and inverse dynamics for lower limb applications using OpenSim. Comput. Methods Biomech. Biomed. Eng., 20(4):436–445, March 2017. doi: 10.1080/10255842.2016.1240789.

[24] G. Durandau, D. Farina, and M. Sartori. Robust real-time musculoskeletal modeling driven by electromyograms. IEEE Trans. Biomed. Eng., 65(3):556–564, March 2018. doi: 10.1109/TBME.2017.2704085.

[25] C. Pizzolato, M. Reggiani, D. J. Saxby, E. Ceseracciu, L. Modenese, and D. G. Lloyd. Biofeedback for gait retraining based on real-time estimation of tibiofemoral joint contact forces. IEEE Trans. Neural Syst. Rehabil. Eng., 25(9):1612–1621, September 2017. doi: 10.1109/TNSRE.2017.2683488.

[26] A. Castellaz, S. Hörmann, A. Seth, B.-J. F. van Beijnum, and F. J. Wouda. Wearable estimation of knee joint contact forces: SiMPLeSENSE, a simulated-IMU pipeline validated against in vivo loads. bioRxiv, 2026.

[27] A. Karatsidis, G. Bellusci, H. M. Schepers, M. de Zee, M. S. Andersen, and P. H. Veltink. Estimation of ground reaction forces and moments during gait using only inertial motion capture. Sensors, 17(1), January 2017. doi: 10.3390/s17010075. Art. no. 75.

[28] A. Karatsidis, M. Jung, H. M. Schepers, G. Bellusci, M. de Zee, P. H. Veltink, and M. S. Andersen. Musculoskeletal model-based inverse dynamic analysis under ambulatory conditions using inertial motion capture. Med. Eng. Phys., 65:68–77, March 2019. doi: 10.1016/j.medengphy.2018.12.021.

[29] J. M. Konrath, A. Karatsidis, H. M. Schepers, G. Bellusci, M. de Zee, and M. S. Andersen. Estimation of the knee adduction moment and joint contact force during daily living activities using inertial motion capture. Sensors, 19(7), April 2019. doi: 10.3390/s19071681. Art. no. 1681.

[30] G. Di Raimondo, M. Willems, B. A. Killen, S. Havashinezhadian, K. Turcot, B. Vanwanseele, and I. Jonkers. Peak tibiofemoral contact forces estimated using IMU-based approaches are not significantly different from motion capture-based estimations in patients with knee osteoarthritis. Sensors, 23(9), May 2023. doi: 10.3390/s23094484. Art. no. 4484.

[31] E. Dorschky, M. Nitschke, A.-K. Seifer, A. J. van den Bogert, and B. M. Eskofier. Estimation of gait kinematics and kinetics from inertial sensor data using optimal control of musculoskeletal models. J. Biomech., 95, October 2019. doi: 10.1016/j.jbiomech.2019.07.022. Art. no. 109278.

[32] E. Halilaj, A. Rajagopal, M. Fiterau, J. L. Hicks, T. J. Hastie, and S. L. Delp. Machine learning in human movement biomechanics: Best practices, common pitfalls, and new opportunities. J. Biomech., 81:1–11, November 2018. doi: 10.1016/j.jbiomech.2018.09.009.

[33] R. D. Gurchiek, N. Donahue, N. M. Fiorentino, and R. S. McGinnis. Wearables-only analysis of muscle and joint mechanics: An EMG-driven approach. IEEE Trans. Biomed. Eng., 69(2):580–589, February 2022. doi: 10.1109/TBME.2021.3102009.

[34] A. Castellaz, F. J. Wouda, and B.-J. F. van Beijnum. Estimating 3D ground reaction forces during daily activities: A reduced sensor setup and virtual pivot point approach. IEEE Trans. Neural Syst. Rehabil. Eng., 33:4277–4287, 2025. doi: 10.1109/TNSRE.2025.3622734.

[35] A. Castellaz, F. J. Wouda, and B.-J. F. van Beijnum. Estimating knee joint contact forces during daily activities using a five-IMU setup. In Proc. 2025 IEEE 21st Int. Conf. Body Sensor Netw. (BSN), pages 1–4, November 2025. doi: 10.1109/BSN66969.2025.11337585.

[36] J. W. van der Voort, L. Voogt, S. Huisken, E. H. G. Oei, B. van Oeveren, J. B. J. van Meurs, B. M. Pluim, S. M. A. Bierma-Zeinstra, and M. van Middelkoop. The LoaD study: The association between different types of physical activity and the progression of knee osteoarthritis—a cohort study protocol. BMJ Open, 15(11), November 2025. doi: 10.1136/bmjopen-2025-107885. Art. no. e107885.

[37] S. L. Delp, F. C. Anderson, A. S. Arnold, P. Loan, A. Habib, C. T. John, E. Guendelman, and D. G. Thelen. OpenSim: Open-source software to create and analyze dynamic simulations of movement. IEEE Trans. Biomed. Eng., 54(11):1940–1950, November 2007. doi: 10.1109/TBME.2007.901024.

[38] A. Seth, J. L. Hicks, T. K. Uchida, A. Habib, C. L. Dembia, J. J. Dunne, C. F. Ong, M. S. DeMers, A. Rajagopal, M. Millard, S. R. Hamner, E. M. Arnold, J. R. Yong, S. K. Lakshmikanth, M. A. Sherman, J. P. Ku, and S. L. Delp. OpenSim: Simulating musculoskeletal dynamics and neuromuscular control to study human and animal movement. PLoS Comput. Biol., 14(7), July 2018. doi: 10.1371/journal.pcbi.1006223. Art. no. e1006223.

[39] A. Rajagopal, C. L. Dembia, M. S. DeMers, D. D. Delp, J. L. Hicks, and S. L. Delp. Full-body musculoskeletal model for muscle-driven simulation of human gait. IEEE Trans. Biomed. Eng., 63 (10):2068–2079, October 2016. doi: 10.1109/TBME.2016.2586891.

[40] A. K. M. Lai, A. S. Arnold, and J. M. Wakeling. Why are antagonist muscles co-activated in my simulation? A musculoskeletal model for analysing human locomotor tasks. Ann. Biomed. Eng., 45(12):2762–2774, December 2017. doi: 10.1007/s10439-017-1920-7.

[41] S. D. Uhlrich, R. W. Jackson, A. Seth, J. A. Kolesar, and S. L. Delp. Muscle coordination retraining inspired by musculoskeletal simulations reduces knee contact force. Sci. Rep., 12(1), July 2022. doi: 10.1038/s41598-022-13386-9. Art. no. 9842.

[42] M. Hagen, D. S. Catelli, F. De Groote, J. Vanrenterghem, S. Verschueren, and D. Gupta. A musculoskeletal model with modified patellofemoral kinematics for improved patellar tendon force estimations across motions with a large range of knee flexion. J. Biomech., 206, September 2026. doi: 10.1016/j.jbiomech.2026.113508. Art. no. 113508.

[43] P. H. Veltink, C. Liedtke, E. Droog, and H. van der Kooij. Ambulatory measurement of ground reaction forces. IEEE Trans. Neural Syst. Rehabil. Eng., 13(3):423–427, September 2005. doi: 10.1109/TNSRE.2005.847359.

[44] H. M. Schepers, H. F. J. M. Koopman, and P. H. Veltink. Ambulatory assessment of ankle and foot dynamics. IEEE Trans. Biomed. Eng., 54(5):895–902, May 2007. doi: 10.1109/TBME.2006.889769.

[45] E. Kristianslund, T. Krosshaug, and A. J. van den Bogert. Effect of low pass filtering on joint moments from inverse dynamics: Implications for injury prevention. J. Biomech., 45(4):666–671, February 2012. doi: 10.1016/j.jbiomech.2011.12.011.

[46] R. Shiavi, C. Frigo, and A. Pedotti. Electromyographic signals during gait: Criteria for envelope filtering and number of strides. Med. Biol. Eng. Comput., 36(2):171–178, March 1998. doi: 10.1007/BF02510739.

[47] A. Burden. How should we normalize electromyograms obtained from healthy participants? What we have learned from over 25 years of research. J. Electromyogr. Kinesiol., 20(6):1023–1035, December 2010. doi: 10.1016/j.jelekin.2010.07.004.

[48] R. Drillis and R. Contini. Body segment parameters. Tech. Rep. 1166-03, Office of Vocational Rehabilitation, Department of Health, Education and Welfare; New York University, School of Engineering and Science, New York, NY, USA, 1966.

[49] G. G. Handsfield, C. H. Meyer, J. M. Hart, M. F. Abel, and S. S. Blemker. Relationships of 35 lower limb muscles to height and body mass quantified using MRI. J. Biomech., 47(3):631–638, February 2014. doi: 10.1016/j.jbiomech.2013.12.002.

[50] T. Seel, J. Raisch, and T. Schauer. IMU-based joint angle measurement for gait analysis. Sensors, 14(4):6891–6909, April 2014. doi: 10.3390/s140406891.

[51] M. Al Borno, J. O’Day, V. Ibarra, J. Dunne, A. Seth, A. Habib, C. Ong, J. Hicks, S. Uhlrich, and S. Delp. OpenSense: An open-source toolbox for inertial-measurement-unit-based measurement of lower extremity kinematics over long durations. J. NeuroEng. Rehabil., 19(1), December 2022. doi: 10.1186/s12984-022-01001-x. Art. no. 22.

[52] D. A. Winter. Biomechanics and Motor Control of Human Movement. Wiley, Hoboken, NJ, USA, 4th edition, 2009. doi: 10.1002/9780470549148.

[53] J. Perry and J. M. Burnfield. Gait Analysis: Normal and Pathological Function. SLACK, Thorofare, NJ, USA, 2nd edition, 2010.

[54] R. P. van Middelaar and J. Reenalda. Estimating tibial bone load during running using only inertial measurement units on the tibias and sternum: A Centre of Pressure approach. J. Biomech., 189, August 2025. doi: 10.1016/j.jbiomech.2025.112839. Art. no. 112839.

[55] H.-M. Maus, S. W. Lipfert, M. Gross, J. Rummel, and A. Seyfarth. Upright human gait did not provide a major mechanical challenge for our ancestors. Nat. Commun., 1(1), September 2010. doi: 10.1038/ncomms1073. Art. no. 70.

[56] A. Castellaz, F. J. Wouda, and B.-J. F. van Beijnum. Estimating 3D GRF using a minimal sensor setup: Exploiting the concept of VPP. In Proc. 2024 IEEE Int. Symp. Med. Meas. Appl. (MeMeA), pages 1–6, June 2024. doi: 10.1109/MeMeA60663.2024.10596802.

[57] I. Belli, S. Joshi, J. M. Prendergast, I. Beck, C. Della Santina, L. Peternel, and A. Seth. Does enforcing glenohumeral joint stability matter? A new rapid muscle redundancy solver highlights the importance of non-superficial shoulder muscles. PLoS One, 18(11), November 2023. doi: 10.1371/journal.pone.0295003. Art. no. e0295003.

[58] S. Hörmann, N. Tümer, A. A. Zadpoor, and A. Seth. Co-contraction index improves estimates of knee joint contact forces: A musculoskeletal modelling study. bioRxiv, 2026.

[59] K. S. Rudolph, M. J. Axe, and L. Snyder-Mackler. Dynamic stability after ACL injury: Who can hop? Knee Surg. Sports Traumatol. Arthrosc., 8(5):262–269, September 2000. doi: 10.1007/s001670000130.

[60] J. M. Bland and D. G. Altman. Statistical methods for assessing agreement between two methods of clinical measurement. Lancet, 327(8476):307–310, February 1986. doi: 10.1016/S0140-6736(86)90837-8.

[61] K. O. McGraw and S. P. Wong. Forming inferences about some intraclass correlation coefficients. Psychol. Methods, 1(1):30–46, March 1996. doi: 10.1037/1082-989X.1.1.30.

[62] T. K. Koo and M. Y. Li. A guideline of selecting and reporting intraclass correlation coefficients for reliability research. J. Chiropr. Med., 15(2):155–163, June 2016. doi: 10.1016/j.jcm.2016.02.012.

[63] W. G. Hopkins. Measures of reliability in sports medicine and science. Sports Med., 30(1):1–15, 2000. doi: 10.2165/00007256-200030010-00001.

[64] J. P. Weir. Quantifying test-retest reliability using the intraclass correlation coefficient and the SEM. J. Strength Cond. Res., 19(1):231–240, 2005. doi: 10.1519/15184.1.

[65] C. O. Kean, R. S. Hinman, K. A. Bowles, F. Cicuttini, M. Davies-Tuck, and K. L. Bennell. Comparison of peak knee adduction moment and knee adduction moment impulse in distinguishing between severities of knee osteoarthritis. Clin. Biomech., 27(5):520–523, June 2012. doi: 10.1016/j.clinbiomech.2011.12.007.

[66] S. P. Messier, S. L. Mihalko, C. Legault, G. D. Miller, B. J. Nicklas, P. DeVita, D. P. Beavers, D. J. Hunter, M. F. Lyles, F. Eckstein, J. D. Williamson, J. J. Carr, A. Guermazi, and R. F. Loeser. Effects of intensive diet and exercise on knee joint loads, inflammation, and clinical outcomes among overweight and obese adults with knee osteoarthritis: The IDEA randomized clinical trial. JAMA, 310(12):1263–1273, September 2013. doi: 10.1001/jama.2013.277669.

[67] Y. Han, X. Li, D. Shi, Y. Feng, X. Ding, and W. Zhang. A synergy-coherence integration method for real-time knee contact force estimation under multiple gait patterns. IEEE J. Biomed. Health Inform., 2026. doi: 10.1109/JBHI.2026.3695311. Early access.

[68] P. Slade, A. Habib, J. L. Hicks, and S. L. Delp. An open-source and wearable system for measuring 3D human motion in real-time. IEEE Trans. Biomed. Eng., 69(2):678–688, February 2022. doi: 10.1109/TBME.2021.3103201.

[69] B. J. Fregly, D. D. D’Lima, and C. W. Colwell. Effective gait patterns for offloading the medial compartment of the knee. J. Orthop. Res., 27(8):1016–1021, August 2009. doi: 10.1002/jor.20843.

[70] Z. F. Lerner, M. S. DeMers, S. L. Delp, and R. C. Browning. How tibiofemoral alignment and contact locations affect predictions of medial and lateral tibiofemoral contact forces. J. Biomech., 48(4):644–650, February 2015. doi: 10.1016/j.jbiomech.2014.12.049.

