## Supplementary Material for "Five Wearable Inertial Measurement Units Estimate Cumulative Internal Knee Load in Early Knee Osteoarthritis in Real Time"


#### S-I Configuration Parameters

The pipeline uses no machine learning: it is based on biomechanical principles, and the estimate for a new person depends only on the five IMU signals, body height and mass, and the configuration parameters in Table S1. Most parameters come from the literature or from our earlier work; one constant, the CoP offset $c$, was fitted to the reference, and the thresholds and smoothing windows of the calibration, contact detection, ankle model, seat model, force smoothing, segmentation and real-time steps were chosen during development on the data of this study.

Table S1. Configuration parameters of the 5-IMU estimate. $H$: body height. Source: *literature* (reference in Section II of the main article); *earlier work*: our previous IMU-based GRF and KCF studies; *fitted*: least-squares fit to the reference; *development*: chosen during development on the data of this study; *design*: a processing choice not adjusted to these data. Settings used only to score the estimate against the reference (cycle pairing, outlier rejection) are given in Section II of the main article.

| Parameter | Value | Source |
| --- | --- | --- |
| *Model and calibration* | | |
| Segment lengths for scaling | femur and patella $0.245\,H$, tibia $0.246\,H$, other segments $H/1.70$ m | literature (Drillis and Contini) |
| Maximum isometric muscle forces | scaled with muscle volumes predicted from height and mass | literature (Handsfield *et al.*) |
| Knee-angle offset | shank forward lean at mid-stance $7^\circ$ | literature (Winter) |
| Application: quiet standing | still for 3 s (angular velocity below $10^\circ$/s) within the 5 s standing phase | development |
| Application: calibration walk | four straight strides per leg | development |
| *Kinematics* | | |
| IMU low-pass filter | 15 Hz | design |
| Kinematics low-pass filter | 6 Hz, as the reference | literature (Kristianslund *et al.*) |
| Pelvis double integration | high-pass filter 0.3 Hz | design |
| Ankle rocker model | low-pass filter 8 Hz, limited to $\pm 50^\circ$ | development |
| *Ground reaction force and center of pressure* | | |
| Segment mass fractions | pelvis with head, arms and trunk 0.678; thigh 0.100; shank with foot 0.061 | literature (Dempster, in Winter) |
| Smoothing of the total GRF | moving average, 0.2 s horizontal, 0.05 s vertical | development |
| Contact detection: swing | mid-swing peak of the shank sagittal angular velocity above $100^\circ$/s | development |
| Contact detection: direction of the swing rotation | chosen per leg in sliding windows of 2 s so that both feet are never in swing at the same time | development |
| Shank center of mass, $r_{\text{com}}$ | 0.57 of shank length from the ankle | literature (Winter) |
| Shank and foot length, $\ell_{\text{s}}$, $\ell_{\text{f}}$ | $0.246\,H$, $0.152\,H$ | literature (Drillis and Contini) |
| CoP offset, $c$ | 0.45 of foot length (leave-one-participant-out 0.44–0.46) | fitted |
| Virtual pivot point | $0.5\,H$ above the mid-hip point | earlier work |


*continued on next page*

Table S1 (continued)

| Parameter | Value | Source |
| --- | --- | --- |
| Smoothing of each foot's force | Savitzky-Golay, 0.11–0.16 s | development |
| Seat model (Timed Up and Go) | hips within 5 cm of the seated height (2nd percentile of the trial's hip height) | development |
| *RMR solver* | | |
| Activation and deactivation time constants | 10 and 40 ms | literature (Belli *et al.*) |
| Tolerance on the model accelerations | 0.1%, relaxed to 0.5% | literature (Belli *et al.*) |
| *Segmentation* | | |
| Splitting of long contacts | contacts longer than 1.4 s; swing at shank angular-velocity peaks above $60^\circ$/s and bursts above $80^\circ$/s (until below 30% of the burst peak) | development |
| Heel strike | contact onset after at least 0.1 s without contact | development |
| Gait-cycle duration | 0.4–3 s | development |
| Toe-off search | from 0.15 s after heel strike | development |
| Start of trial not analyzed | 0.25 s (start-up of the RMR solver) | design |
| Steady walking | gait cycle of at most 1.6 s and both shanks swinging faster than $250^\circ$/s | development |
| Stair ascent and descent | pelvis rise or fall of more than 5 cm | development |
| Sit-to-stand | onset at 5% of the peak forward angular velocity of the pelvis (searched within 2.5 s), end at 95% of the pelvis rise | development |
| Turn | 5% to 95% of the change in pelvis heading | development |
| *Real-time implementation* | | |
| Algorithmic latency | 0.35 s | development (effect of the algorithmic latency; main article, Fig. 6(d)) |
| Change of the direction of the swing rotation | applied once the change has lasted 1 s | development |
| Seated hip height | lowest value so far of the 0.5 s running median | development |
| Leg-sensor heading tracker (application) | 4 s | development |
| Fixed-lag windows | 3 s (contact, ankle, GRF, coordinate filter); 1 s of 240 Hz samples (IMU filter); 10 s (pelvis double integration) | design |
| Recomputed history | contact and ankle values of the last 1.5 s | design |
| Lifted foot (application, live use only) | on level ground, a foot whose lowest sole point is more than 5 cm above that of the other foot carries no load | development |

### S-II Instrumentation, Synchronization, and Reference Processing

#### S-II-A Synchronization and Coordinate Frames

This subsection gives the synchronization and coordinate frames summarized in Section II-B of the main article. The systems shared no trigger, so we synchronized them from the data. MVN reconstructs the body from the IMU data and outputs virtual markers: points on its body model that take the place of the markers of optical motion capture. We synchronized the MVN virtual markers with the raw IMU signals by one clock offset per participant ($-15$ to $-7$ ms), the median lag between the gyroscopes of the shank and foot sensors and the angular speed of the same segments in the MVN reconstruction; MVN computes the markers from the same IMU samples, so the two clocks do not drift. We synchronized the force shoes through their own gyroscopes and a residual lag (within $\pm 80$ ms) that best matched the vertical force to body mass times the vertical acceleration of the center of mass plus gravity; we estimated this lag per trial where the trial was long enough and the estimate consistent (94 of 150 trials), and otherwise took the participant's median over the overground or treadmill trials (56 trials). We synchronized the EMG through the gyroscopes of the EMG sensors. We expressed positions, orientations and forces in the ground frame of the OpenSim model, whose $y$ axis points upward and whose $x$ and $z$ axes are horizontal. Directions relative to the body are given in heading frames: the heading frame of the pelvis, or of a foot, has its $x$ axis along the horizontal projection of that segment's forward axis, its $y$ axis upward and its $z$ axis to the right. The body frames of the model move with the segments; the tibia frame, for example, has its $y$ axis along the long axis of the tibia.

#### S-II-B Reference Processing

This subsection gives the processing of the reference summarized in Section II-C of the main article. We lowered the virtual markers of the MVN reconstruction, except those of the feet, by the 4.8 cm shoe sole, shifted all markers of a trial vertically when the feet were more than 2 cm off the floor in a level reference window, and on the treadmill removed the horizontal drift below 0.3 Hz. We tracked the markers with OpenSim inverse kinematics [1, 2] on a full-body model [3] with the modifications of Lai *et al.* [4] and Uhlrich *et al.* [5], which we scaled by hand to each participant and gave the patellofemoral kinematics of Hagen *et al.* [6]. We removed the offset of the force-shoe signals during swing, low-pass filtered them (15 Hz) and rotated them into the ground frame with each plate's orientation: pitch and roll integrated from its gyroscope starting from a foot-flat instant, and heading from the foot markers. We resampled the forces to the samples of the kinematics, starting at the first sample of the MVN virtual-marker data of the trial. We computed the center of pressure on the contact surface [7, 8] for forces above 100 N (below it, the CoP, a moment divided by a small force, is unreliable) and low-pass filtered force and moment at 6 Hz, the cut-off of the kinematics, because force and movement data should be filtered alike [9]; all these filters were second-order zero-phase Butterworth filters. We band-pass filtered the EMG (20–450 Hz), rectified it and low-pass filtered it at 9 Hz [10] (fourth-order zero-phase Butterworth filters), which gives the smoothed rectified EMG (SRE). We removed narrow artifacts from the SRE and normalized each channel to the highest level reached in any activity or maximal contraction (mean of the three highest one-second maxima), an activity-based normalization that suits people who may not reach a true maximal contraction [11]. We clipped the normalized SRE at 1.

### S-III IMU-Based Estimate and RMR Solver: Details

#### S-III-A Sensor-to-Segment Calibration

To calibrate the sensors to the body segments [12], we used only the calibration block at the start of the measurement session: its quiet standing (in three participants beginning up to 7 s before the annotated block), its bows and its straight steps, but not its leg movements. We placed each sensor on its segment with OpenSense [13] from quiet standing, assuming that the body was in the standing pose of the model. We used the bows to define the mediolateral (flexion) axis of the pelvis: during a bow, the pelvis rotates about this axis, which the pelvis gyroscope measures. We used the straight steps to define the flexion axes of the thigh and shank: the knee moves mainly as a hinge, so the thigh and shank rotate about a common knee axis, which we estimated from the two gyroscopes with the method of Seel *et al.* [12]. Because the thigh and shank share this axis, it must make the same angle with the vertical in both sensors at every instant. Unlike the original method, we fitted the axis with this constraint. Each sensor finds the vertical from gravity with its accelerometer, whereas the heading of the axis would need the magnetometer; the constraint is therefore not affected by magnetic disturbances. Finally, we set the knee-angle offset (the knee angle that corresponds to the straight knee of the model) so that the median forward lean of the shank at mid-stance of the calibration steps, $\theta_{\mathrm{s}}$, was $7^\circ$, the normative ankle dorsiflexion at mid-stance [14]. With the foot flat, the shank lean equals the ankle angle; in the reference kinematics, the median over participants of the affected leg's mid-stance ankle angle in walking was $7.2^\circ$ (range 2.6–$14.0^\circ$). We offset the shank and knee angles by $\Delta\theta = 7^\circ - \mathrm{median}(\theta_{\mathrm{s}})$.

#### S-III-B Contact Detection and Force Smoothing

We smoothed the total GRF [(1) of the main article] with moving averages (0.2 s horizontal, 0.05 s vertical) in the heading frame of the pelvis. Foot contact was detected from the sagittal angular velocity of each shank (Section II-D3 of the main article). The direction of the swing rotation can reverse within a trial, for example on the stairs, so we chose it per leg in 2 s sliding windows such that both feet are never in swing at the same time; this needs no activity labels. The ankle model, the knee-angle offset and the GRF all used this contact. Several steps of the estimate need a threshold or a smoothing window, for example the angular velocity that marks a swing. After the force was split between the feet with the virtual pivot point [(3) of the main article], we smoothed each foot's force afterwards (first-order Savitzky-Golay filter, 0.11–0.16 s).

#### S-III-C Seat Model and Pelvis Height

In the Timed Up and Go trials, known from the protocol, while the hips are within 5 cm of their seated height (the 2nd percentile of the trial's hip height), the seat carries part of the body weight; from the balance of a body supported under the hips and at the feet, the feet carry the share

$$s = \text{clip}_{[0,1]} \left( \frac{x_{\text{com}} - x_{\text{hip}}}{x_{\text{feet}} - x_{\text{hip}}} \right) \tag{S1}$$

of the total GRF $\mathbf{F}_{\text{GRF}}$ [(1) of the main article], with $x$ along the pelvis heading and $x_{\text{feet}}$ the mean CoP of the feet in contact. The IMUs do not measure the height of the pelvis above the floor. On level ground, we therefore set the pelvis height so that the lowest point of the foot in contact stayed at floor level. On the stairs, where the floor level changes from step to step, we instead kept the lowest point of the foot in contact at a constant height while it was in contact (stair rule); the protocol identified the stair trials.

#### S-III-D Trial Alignment

We cut each trial of the protocol from the continuous recordings of both systems and call the reference system's recording of a trial the reference trial. To compare the estimate with the reference sample by sample, we trimmed each IMU trial to the start and end of its reference trial and down-sampled it to the time stamps of the reference trial (Section II-D2 of the main article). We identified the calibration block from the session annotation and used the participant's measured body height (Table I of the main article).

#### S-III-E Ankle Angle Accuracy

In the reference kinematics, the forward lean of the shank in foot flat matched the ankle angle with an RMSE of RMSE 1.1–5.1$^\circ$, mostly a constant offset per participant. Against the reference, the resulting ankle angle had a median RMSE of 2.7$^\circ$ in walking, 2.3$^\circ$ on the treadmill and 4.3$^\circ$ on the stairs in foot flat, and 6.5$^\circ$, 7.5$^\circ$ and 11.9$^\circ$ over the whole cycle. The IMU knee angle went below 0$^\circ$ in 3% of the samples, where the patellofemoral functions of the model were extrapolated.

#### S-III-F RMR Solver: Tolerances and Actuators

It accepts a mismatch of up to 0.1%, or up to 0.5% in samples where no solution exists within 0.1%. In 0.03%–0.04% of the samples with IMU inputs and in one sample with reference inputs, no solution existed within either tolerance. Reserve actuators are ideal joint torques that supply the moments the muscles of the model cannot produce; their weight makes them costly, so they act only where the muscles fall short. Each reserve actuator produces its control times an optimal moment, 2.5 N·m for all joints except hip rotation. The hip rotator muscles of the model were too weak to produce the hip rotation moment required by the kinematics in some samples. We therefore gave the hip rotation reserve actuators an optimal moment of 30 N·m, so that they could supply the missing moment at a lower cost. The six pelvis residual actuators, which absorb the mismatch between the kinematics and the GRF, and the lumbar and arm actuators were not part of the objective, so they were free. The two models differed only in scaling and muscle strength; the IMU models did not restrict the joint angles to the ranges of the model (the reference kinematics stayed within them).

### S-IV Segmentation, Pairing, and Exclusions

This section gives the rules summarized in Section II-F2 of the main article.

#### S-IV-A Timed Up and Go Phases

From the 5-IMU kinematics, the sit-to-stand ran from the movement onset to 95% of the pelvis rise. We found the onset by going back from the peak forward angular velocity of the pelvis, searched within 2.5 s before the middle of the rise, to where it fell below 5% of that peak. The turn ran from 5% to 95% of the change in pelvis heading, and the walking cycles lay between the sit-to-stand and the turn.

#### S-IV-B Activity Labels

We labeled a free-walking gait cycle as steady walking when it lasted at most 1.6 s and both shanks swung faster than 250$^\circ$/s, and otherwise as daily activity. We labeled a stair gait cycle as ascent or descent when the pelvis of the 5-IMU kinematics rose or fell by more than 5 cm, and the treadmill gait cycles by the protocol speed.

#### S-IV-C Reference Cycles and Pairing

For the reference, we found the steps with the instrumented force shoes: heel strike and toe-off when the affected shoe's vertical force rose above or fell below 50 N for at least 0.1 s. We paired each IMU-detected gait cycle with the reference gait cycle whose heel strikes lay within 0.3 s of its own. We paired each Timed Up and Go phase with the reference phase, found from the reference kinematics (sit-to-stand from the onset of the trunk lean, turn with the same rule as above). We compared each condition over its own window. The reference cycles took the activity label of their paired IMU cycle. To score the IMU labels, we also labeled the reference cycles independently (steady walking: pelvis speed at or above 0.6 m/s throughout the cycle; stairs: height of the heel marker). The IMU labels agreed with these reference labels in 93% of the free-walking cycles and 79% of the stair cycles.

#### S-IV-D Exclusions

The force shoes do not measure support from the chair or the handrail. We therefore did not score gait cycles within 1 s of a stretch in which the shoes carried less than 5% of body weight for more than 0.3 s; the sit-to-stand and turn phases were exempt. Of 4210 IMU-detected cycles, 158 had no matching reference step (107 in daily activity), 7 contained two reference steps and 1 lay next to unmeasured support; these 166 were not scored. We excluded a cycle from all three conditions if any of them contained a non-converged RMR solver sample or a single-sample force spike (more than 2 BW from an 11-sample running median): 51 of 4044 paired cycles (1.3%), 27 of them on the treadmill, leaving 3993. Four of these were sit-to-stand phases, in which the solver did not converge for either IMU-based condition: all three of participant S09 and one of S08. The sit-to-stand comparisons therefore include nine participants (26 of 30 phases).

### S-V Real-Time Implementation: Details

In real time, only the data up to the newest sample exist. We kept the offline algorithms, including the zero-phase filters, instead of replacing them with causal filters, so that the real-time estimate stays as close as possible to the offline one. To give these algorithms the later data they need, the pipeline outputs each sample a fixed algorithmic latency after it was measured (0.35 s in the application). In effect, the application shows the knee force of each moment 0.35 s late and uses these 0.35 s to see how the step continues. The window lasts 3 s for the contact detector, the ankle model, the GRF and the 6 Hz filter of the model coordinates, 1 s of the 240 Hz samples for the 15 Hz filter of the IMU signals, and 10 s for the double integration of the pelvis acceleration. Contact and ankle values older than 1.5 s are no longer recomputed. The velocities and accelerations for the RMR solver are central differences of the filtered coordinates at the output sample.

The real-time estimate differs from the offline estimate in four ways (Table S2). First, the steps above run on these windows instead of the whole trial. Second, steps that offline use the whole trial use only the data so far. The direction of the swing rotation of a shank can change within a trial (Section II-D3 of the main article); such a change must last 1 s in both pipelines, but offline it is applied from its start and in real time only once it has lasted 1 s. The seated hip height is the lowest value so far of the 0.5 s running median of the hip height, instead of the 2nd percentile of the trial, and the leg-sensor headings are aligned with their mean so far instead of their mean over the trial. Third, events that have not yet occurred are predicted: the stance in progress gets the median length of the previous stances, the swing in progress the median length of the previous swings, and the first stride the typical stance and swing durations of the calibration walk. Fourth, because the output trails the input, the last 0.35 s of a recording is not output.

In three participants, the calibration-block walk had fewer straight strides than the application requires. We continued their calibration walk with the walking steps of the first Timed Up and Go trial, in the same direction. We excluded that trial from the comparisons of the two calibrations, which therefore used 147 trials. In one participant, the walk ended with three straight strides on one leg, which the application accepts. As offline, the activity of each trial selected the stair rule and the seat model.

We measured the effect of the algorithmic latency on the first free-walking trial of every participant at 0.10, 0.15, 0.20, 0.25, 0.35 and 0.50 s, with both calibrations (the application's calibrated once per participant and reused at every latency), as the RMSE of the affected knee's KCF against the reference from 2.25 to 20 s. The sampling rate stayed at 120 Hz. A longer algorithmic latency gives the contact detector, the ankle model and the filters more of the stance phase in progress.

Table S2 lists every step in which the real-time estimate differs from the offline estimate, and the steps that only the application adds for live use. The real-time column is the pipeline evaluated in the main article, which streamed the recorded 240 Hz data; of the application column, only the application's calibration was part of that evaluation.

Table S2. Offline estimate, real-time estimate and application. *Same*: as in the column to the left. Real time: output emitted 0.35 s after each sample (algorithmic latency), from the data up to the newest sample.

| Step | Offline | Real time (evaluated) | Application (live use) |
| --- | --- | --- | --- |
| IMU data | 240 Hz (Xsens), whole trial | 240 Hz (Xsens), streamed sample by sample | 60 Hz (Movella DOT), interpolated to 120 Hz; a late sensor carried forward with its gyroscope for up to 0.05 s (not the shanks) |
| Zero-phase filters, centered moving averages, Savitzky-Golay | whole trial | trailing window of 3 s (IMU filter: 1 s of 240 Hz samples), read 0.35 s before its end | same |
| Pelvis double integration | whole trial (padded by 5 s) | last 10 s | same |
| Contact detection | whole trial; a change of swing direction that lasts at least 1 s is applied from its start | trailing window of 3 s; a change of swing direction is applied once it has lasted 1 s; values older than 1.5 s fixed | same |
| Ankle model | stance and swing lengths known | stance and swing in progress: median length of the previous ones; first stride: priors from the calibration | same |
| Leg-sensor heading alignment | mean over the trial | mean so far | 4 s tracker that follows magnetic drift |
| Seated hip height (seat model) | 2nd percentile of the trial's hip height | lowest value so far of the 0.5 s running median | no seated mode; seat model not used |
| Activity | from the protocol | from the protocol | selected by the user (level walking or stairs) |
| Lifted foot | – | – | on level ground, a foot more than 5 cm above the other carries no load |
| Inverse kinematics | OpenSense (OpenSim) | Gauss-Newton on an analytic kinematic chain, same objective | same |
| RMR solver | sequential quadratic programming (rmr-solver-py) | quadratic program (DAQP) from the previous sample's solution; same objective, bounds and tolerances | same, in a second process (same KCF) |
| Calibration | quiet standing, bows, straight walk with hinge-joint constraint | offline calibration, or the application's (evaluated separately) | quiet standing and a walk of four straight strides per leg; no bows; sensors turned onto the pelvis's medio-lateral axis |
| End of recording | whole trial | last 0.35 s not output | same |

#### S-V-A Solvers and Evaluation

This subsection and the two following give the real-time material that the main article summarizes in Sections II-H, III-D and IV.

We also re-implemented the two solvers for speed, without changing the problems they solve. We solved the inverse kinematics with the Gauss-Newton method on an analytic kinematic chain of the model, with the same objective as OpenSense. We solved the RMR problem as a quadratic program (DAQP) with the same objective, bounds and tolerances as the offline RMR solver, which uses sequential quadratic programming. Each sample's quadratic program starts from the solution of the previous sample, which shortens the solution time. We measured the combined effect of all these differences by streaming the recorded trials with the offline calibration (Section III-D of the main article).

We evaluated the real-time pipeline on four questions: how much the real-time processing changes the estimate, how much the application's short calibration changes it, how the accuracy depends on the algorithmic latency, and how long the processing takes (Table S3). We streamed the recorded 240 Hz IMU data of the trials at an algorithmic latency of 0.35 s. We used two calibrations. The final offline calibration shows the effect of the real-time processing alone; we streamed all 150 trials with it. The application's own calibration shows the effect of the short calibration used in live use. We computed it from each participant's calibration block, played back as five 60 Hz sensors with their own clocks and 5–40 ms radio jitter; the comparison of the two calibrations used 147 trials (this section).

We compared the real-time KCF on the cycles analyzed offline (3982 of 3993; the other 11 ended within the algorithmic latency of the end of a recording) with the same load measures, within-participant changes and repeatability analysis, and compared the participants' RMSE per activity with paired Wilcoxon signed-rank tests, real time against offline and the application's against the offline calibration in real time, Holm-corrected over the 22 tests (11 activity segments, each with two comparisons). We measured the effect of the algorithmic latency (0.10–0.50 s) on the first free-walking trial of every participant with both calibrations, and the processing time of every sample on one laptop core (this section and Section S-VI).

#### S-V-B Real-Time Results in Full

We implemented the 5 IMUs estimate as a causal pipeline: it outputs each sample a fixed algorithmic latency of 0.35 s after the sample was measured, using only the data recorded up to that moment (Section II-H of the main article). We built it into an application (LoaDSense) that streams five wireless IMUs, calibrates from a standing pose and a short walk, and displays the KCF of both knees [Figs. 1 and 6(a) of the main article; Figs. S1–S3]. On one laptop core, the processing time was a median of 3.9 ms per sample (95th percentile 4.5 ms), less than half the 8.3 ms sampling interval at 120 Hz; 0.5% of samples took longer, which allows a maximum sustainable sampling rate of about 250 Hz. The estimated end-to-end latency was about 0.48 s (Section II-H of the main article). With the RMR solver in a second process, as in the application, the KCF was identical. Streamed at 120 Hz, the kinematics then took a median of 2.4 ms per sample and the RMR solver 1.9 ms, and each sample's KCF was available 4.5 ms after its processing started (95th percentile 5.2 ms). Streamed as fast as possible, the pipeline ran at 3.7 times real time with two processes and 2.1 times with one (all timing measures in Table S3).

With the offline calibration, the real-time KCF of all 150 trials differed from the offline estimate by a median of 0.04–0.08 BW per activity (sit-to-stand 0.16 BW), and its RMSE against the reference was unchanged [0.68 against 0.67 BW over all activities; no significant difference in any activity, Holm-corrected Wilcoxon tests; Fig. S6]. With the application's own calibration, the RMSE rose to 0.71 BW (0.67 BW on the same 147 trials with the offline calibration), by at most 0.11 BW in walking, on the treadmill and on the stairs (significantly only over all activities, by a median of 0.05 BW; Wilcoxon signed-rank test, $W = 0$, $n = 10$, Holm-adjusted $p = 0.043$), but to 1.43 BW in the sit-to-stand. There, the thigh-sensor axes, found from only four calibration strides, produced cross-talk at $90^\circ$ hip flexion: a small error in these axes made part of the hip flexion appear as hip adduction and rotation. With this short calibration, the real-time estimate still captured within-person changes in impulse between activities [$r = 0.71$, direction correct in 84% of changes of at least 0.25 BW·s, against 0.79 and 88% with the offline calibration; Fig. 6(b) of the main article], and the MDC of its walking impulse matched the offline estimate at any number of cycles [one trial 0.11 BW·s for both; Fig. 6(c) of the main article], below the 0.23 BW·s early-to-established difference from five cycles on. In free walking, the error against the reference depended on the algorithmic latency in the same way with both calibrations [Fig. 6(d) of the main article]: it was unchanged from 0.35 s upward (0.57 BW with the offline calibration, 0.59 BW with the application's) and degraded below 0.25 s (to 1.2–1.3 BW at 0.10 s); the application's calibration added 0.02–0.03 BW from 0.25 s upward.

#### S-V-C Discussion of the Real-Time Implementation

On one laptop core, the pipeline ran within the sampling interval and was as accurate as offline; the application splits the work over two cores, which leaves room for the display and for slower computers. Previous real-time KCF biofeedback used an EMG-driven model fed by laboratory motion capture and force plates [15]; other real-time systems computed joint moments and muscle forces from the same laboratory inputs [16, 17] or the medial KCF from EMG alone [18], and IMU-based real-time systems estimated kinematics [19]. An end-to-end latency of about half a second is too long to correct a step while it happens, but adequate for feedback after each step or walk and for load alerts. It cannot be shortened much: toe-off is known only after it has occurred, the zero-phase filters need later data, and the error rose steeply below 0.25 s with both calibrations [Fig. 6(d) of the main article]. The application's short calibration captured within-person changes in impulse and left the walking MDC unchanged, but failed in deep hip flexion (sit-to-stand), where the thigh-sensor axes estimated from only four strides caused cross-talk from hip flexion into hip adduction and rotation; the offline calibration, with the hinge-joint constraint on a longer walk and the pelvis axis from bows, did not show this. One sit-to-stand, a movement patients already make every day, would add hip flexion to the calibration with little effort, but whether it removes the cross-talk remains to be tested.

### S-VI Timing of the Real-Time Pipeline

We measured the processing time of every sample on the same trials (2–20 s) on one core of a laptop (Apple MacBook Pro, M3 Pro, 18 GB RAM, macOS 15.5). The pipeline runs in interpreted Python (CPython 3.11, no just-in-time compilation), and its numerical work is done in compiled libraries: NumPy 1.25.2 and SciPy 1.16 for the kinematics and filters, the OpenSim 4.5.2 application programming interface for the model dynamics, and the DAQP 0.9.1 quadratic-programming solver in the RMR solver. The maximum sustainable sampling rate is the inverse of the processing time per sample. We timed the application's two-process configuration on the same trials, streamed as fast as possible and paced at the 120 Hz of live use, from the start of each sample's processing to its KCF. Paced samples take slightly longer than samples processed back to back, because the processor idles between them.

Table S3 gives the timing of the real-time pipeline on the first free-walking trial of every participant (2–20 s, 21 600 samples in total), streamed at 0.35 s algorithmic latency on one laptop (Apple MacBook Pro, M3 Pro, 18 GB RAM, macOS 15.5; Python 3.11). Each configuration was streamed as fast as possible, which gives the throughput, and paced at the 120 Hz of live use. With two processes, as in the application, the RMR solver runs in a second process; the processing time of the main process then excludes it.

Table S3. Timing of the real-time pipeline. (a) Processing time per sample of the main process (median, 95th and 99th percentile, maximum), share of samples that took longer than the 8.3 ms sampling interval at 120 Hz, time from the start of a sample's processing to its KCF (median, with the 95th percentile in brackets), median processing time of the RMR solver in the second process, and real-time factor (samples processed per second divided by 120). Streamed as fast as possible with two processes, samples queue for the second process, which lengthens the time to the KCF. (b) Median processing time per sample of each stage (one process, as fast as possible); together, the stages are the whole processing of a sample.

(a)

| Configuration | Median (ms) | P95 (ms) | P99 (ms) | Max (ms) | $>$8.3 ms (%) | Time to KCF (ms) | RMR process (ms) |
| --- | --- | --- | --- | --- | --- | --- | --- |
| One process, as fast as possible (2.1$\times$ real time) | 3.87 | 4.51 | 6.22 | 117.4 | 0.51 | 3.86 (4.37) | – |
| One process, paced at 120 Hz | 4.55 | 5.17 | 6.74 | 118.6 | 0.49 | 4.57 (5.17) | – |
| Two processes, as fast as possible (3.7$\times$ real time) | 2.17 | 2.44 | 2.74 | 7.3 | 0.00 | 4.50 (16.46) | 1.79 |
| Two processes, paced at 120 Hz | 2.44 | 2.75 | 3.06 | 9.3 | 0.03 | 4.52 (5.20) | 1.95 |

(b)

| Stage | Median (ms) |
| --- | --- |
| Sensor orientations | 0.11 |
| Inverse kinematics | 0.59 |
| IMU filter (15 Hz) | 0.16 |
| Contact detection and ankle model | 0.47 |
| Ground reaction forces and pelvis translation | 0.78 |
| Filter of the model coordinates (6 Hz) | 0.03 |
| RMR solver | 1.72 |

### S-VII The LoaDSense Application

LoaDSense is the application in which we implemented the real-time 5-IMU estimate (minimum activation; Section II-H of the main article). It runs on macOS and Windows, connects to five Movella DOT sensors over Bluetooth, and computes the knee contact force of both knees for every sample at 120 Hz, with a fixed algorithmic latency of 0.35 s. The DOT sensors stream their data at 60 Hz, the highest rate they offer in real-time streaming mode, lower than the 240 Hz of the Xsens sensors used in the study; the application interpolates the sensor orientations and the filtered accelerations and angular velocities to the 120 Hz samples, and in the study we computed the application's calibration from the calibration block played back as five 60 Hz sensors (Section II-H of the main article). The kinematics and the RMR solver run in two separate processes. The workflow consists of three steps, shown at the top of the window: *Sensors* (Fig. S1), *Calibrate* (Fig. S2) and *Live* (Fig. S3). The panel on the left stays in every step: it shows the five sensors on a drawing of the body with their battery level, and the current step with its next action. The application can also replay a recorded session instead of live sensors; we took the screenshots in this mode, with the recording of one participant (S01), so the source and demo controls in the figures belong to this mode.

The application (LoaDSense), written in Python and tested on macOS and Windows, adds the steps needed for live use. It connects to five wireless IMUs (Movella DOT) over Bluetooth Low Energy. These sensors stream at 60 Hz, the highest rate of their real-time streaming mode, instead of the 240 Hz of the sensors used in the study; the application interpolates their signals to the 120 Hz samples. A sensor whose data arrive late is carried forward with its gyroscope for up to 0.05 s, except the shank sensors, whose gyroscopes time the toe-off. The leg-sensor headings are aligned with a 4 s tracker that follows magnetic drift. The application calibrates from a quiet standing pose and a level walk that stops at four straight strides per leg, from which it estimates the forward direction, the leg-sensor headings, the knee-angle offset and the stride priors. Unlike the offline calibration, it uses no bows, and instead of applying the hinge-joint constraint it turns the shank sensors, and the thigh sensors where this makes the knee more hinge-like, so that their flexion axes lie on the pelvis's mediolateral axis during the walk. The user selects level walking or stairs; the application has no seated mode yet and therefore does not use the seat model. On level ground, a foot whose lowest sole point is more than 5 cm above that of the other foot carries no load, because a foot lifted slowly while standing produces no swing peak for the contact detector. Of these steps, only the application's calibration was part of the evaluation. The end-to-end latency of the application, from a movement to the display of its force, adds three delays to the 0.35 s algorithmic latency: the radio transmission of the sensor data (about 20 ms), the wait for the data of the shank sensors, which the pipeline needs before it processes a sample (about 30 ms), and a display buffer that smooths the irregular arrival of the Bluetooth data (about 80 ms). We estimated these delays from a recording of the DOT sensors; together they give an end-to-end latency of about 0.48 s. The processing time of a sample (Section S-VI) is small in comparison.

In the application, the RMR solver runs in a second process, on another core, while the first process computes the kinematics of the following samples. The samples are solved in order, each from the previous solution, so the KCF is the same as in one process.

### S-VIII Supplementary Results

Fig. S4 shows the waveform agreement per activity summarized in Section III-A of the main article, and Fig. S5 the repeatability and minimal detectable change reported in Section III-C.

#### S-VIII-A Additional Results

These results complement Sections III-B and III-C of the main article. We assessed classification with Cohen's $\kappa$ over all gait cycles for the dominant gait peak, over all cycles for high-load cycles (peak at or above the 75th percentile of the reference peaks, pooled over activities), and over participants for their tertile within each activity (quadratic weights). The pooled agreement reflects the differences between activities: within one activity the participants differed little (steady walking: between-participant standard deviation of the reference 0.17 BW·s for the impulse, 0.38 BW for the peak), and neither measure ranked them well (impulse ICC $-0.03$ to 0.77, steady walking 0.34–0.35; peak $-0.26$ to 0.41, except 0.69 in stair ascent with the CCI information). Peak-based classification was weak ($\kappa$ $-0.03$ to 0.25 for the dominant gait peak, high-load cycles and the participant's tertile within an activity).

In free walking and on the treadmill, the stable participant offsets of the IMU-minus-reference difference had a standard deviation across participants of 0.17–0.34 BW·s for the impulse and 0.37–0.65 BW for the peak (steady walking, 5 IMUs: 0.18 BW·s, against 0.05 BW·s between trials); in the Timed Up and Go and on the stairs, where the stable offset explained 11%–83% of this variance, their standard deviation was 0.16–0.67 BW·s for the impulse and 0.17–0.87 BW for the peak.

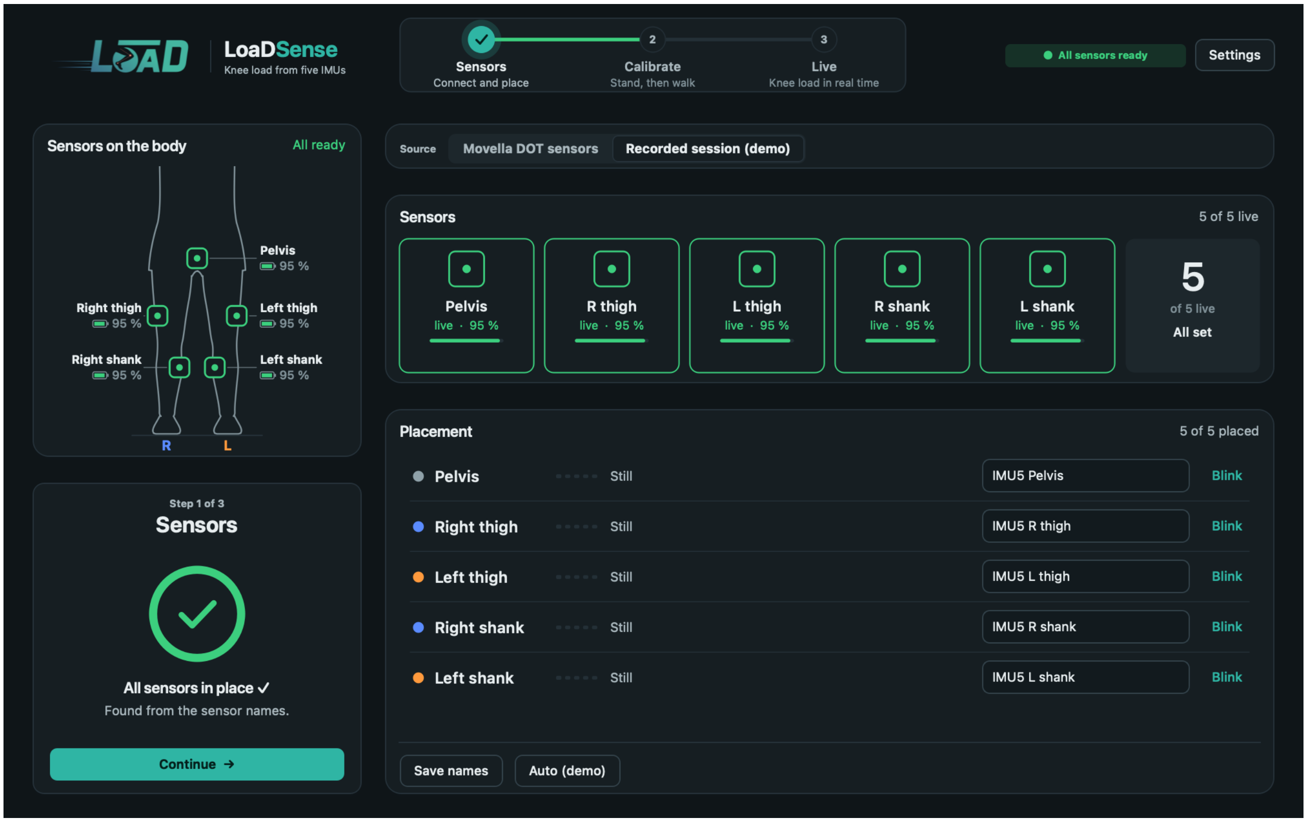



Fig. S1. Sensors: connecting the five sensors and linking each to its segment. Source: live Movella DOT sensors, or a recorded session to try the application without sensors. Sensors: the five sensors found by the Bluetooth scan, each with its connection state and battery level; the application connects to them itself, without pairing in the operating system. Placement: each body segment (pelvis, right and left thigh, right and left shank) is linked to one sensor. The links are found from the names stored in the sensors, or from the placement this computer remembers for the same sensors; otherwise the user picks the sensor of each segment from a list. A motion meter next to each segment moves when its sensor moves, and *Blink* flashes the sensor's light, so the user can check that each sensor is on the right segment. *Save names* writes the segment names into the sensors, so the next session links them by itself. Right side in blue, left side in orange, as in the other figures. The step can be completed only when all five segments have a sensor (*Continue*).

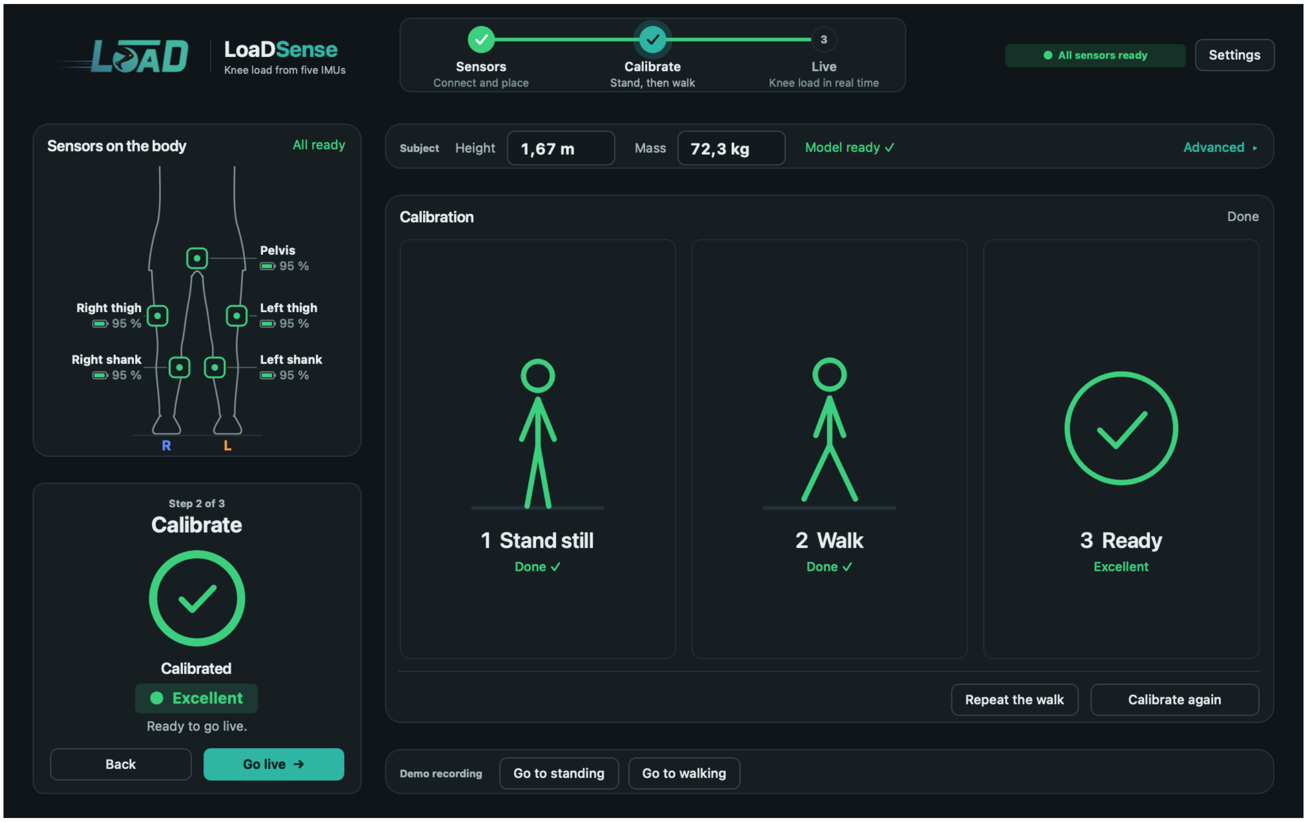


Fig. S2. Calibrate: model and sensor-to-segment calibration. Subject: body height and mass, from which the musculoskeletal model is scaled (*Model ready*); *Advanced* sets the forward walking direction (found from the walk by default). Calibration, in three phases: 1, the person stands still and upright with the feet apart for 5 s (static pose); 2, the person walks straight at a normal pace for about 10 s, and the phase ends by itself after four straight strides; turning around is allowed; 3, the application rates the calibration (excellent, good or poor) from the spread of the knee angle at heel strike between strides and from how clearly the walking direction was found, and shows a warning when the user has to act. *Repeat the walk* repeats phase 2 only, *Calibrate again* repeats both phases. *Go live* opens the live view. The *Demo recording* buttons appear only in replay mode and move the recording to its standing and walking parts.

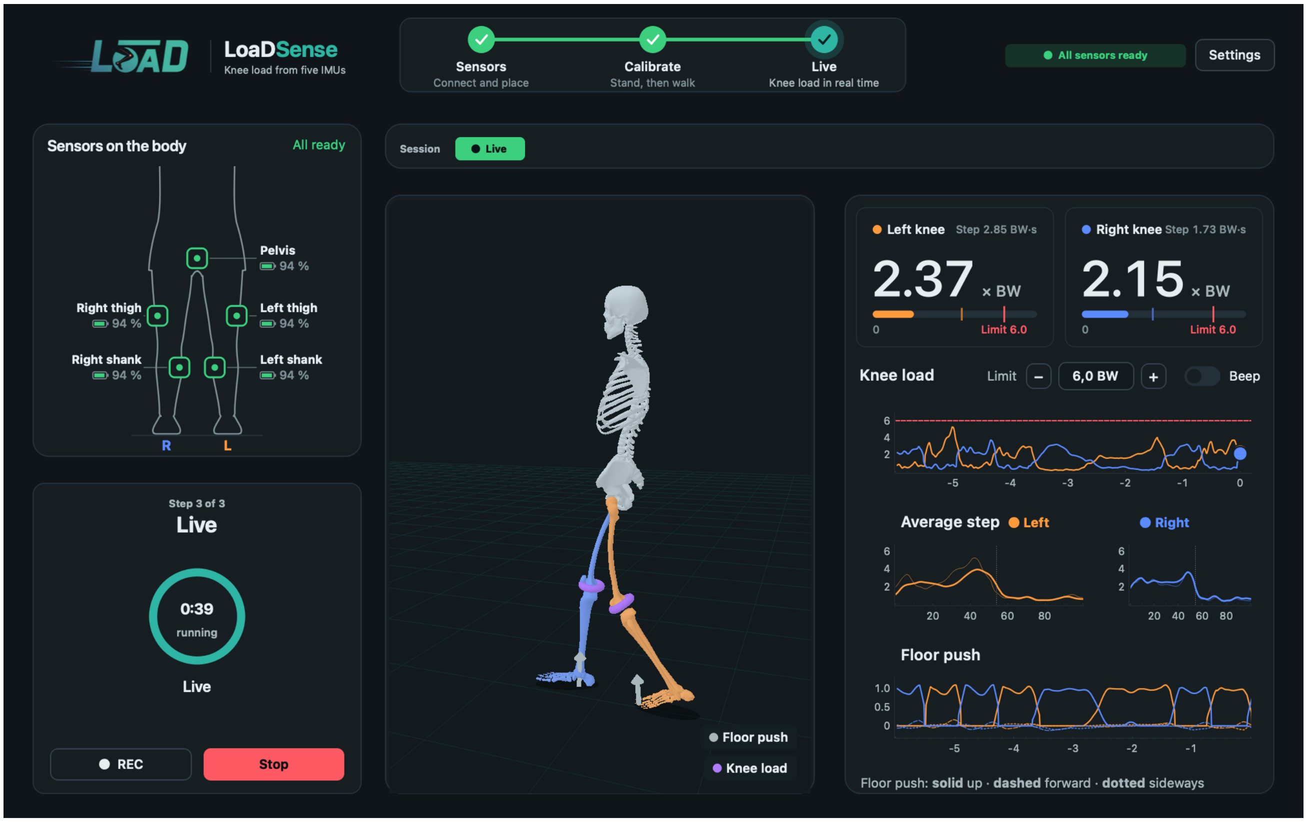


Fig. S3. Live: the knee load in real time. Center: the scaled musculoskeletal model moved by the estimated kinematics, with the ground reaction force of each foot (arrow, *Floor push*) and the knee contact force at each knee (purple ring, *Knee load*); right leg blue, left leg orange. Left knee, right knee: the current knee contact force in body weights (BW); the bar shows the force from 0 to 1.25 times the warning limit, with a tick at the highest value of the last 2 s and the warning limit in red. *Step*: the stance impulse of the last step (BW·s), the measure we propose to follow over time. Knee load: the knee contact force of both knees over the last 6 s, with the warning limit dashed; the limit can be changed and can trigger a sound (*Beep*), and the panel of a knee turns red above it. Average step: the knee contact force over the gait cycle (heel strike to heel strike, 0%–100%) of each leg, as the mean and standard deviation of the straight walking steps so far, with the last step as a thin line and toe-off as a dotted vertical line. Floor push: the ground reaction force of each foot over the last 6 s in body weights, vertical (solid), forward (dashed) and sideways (dotted). REC saves every sample and every step to the session folder. Screenshot 39 s into the live replay of free walking (participant S01).

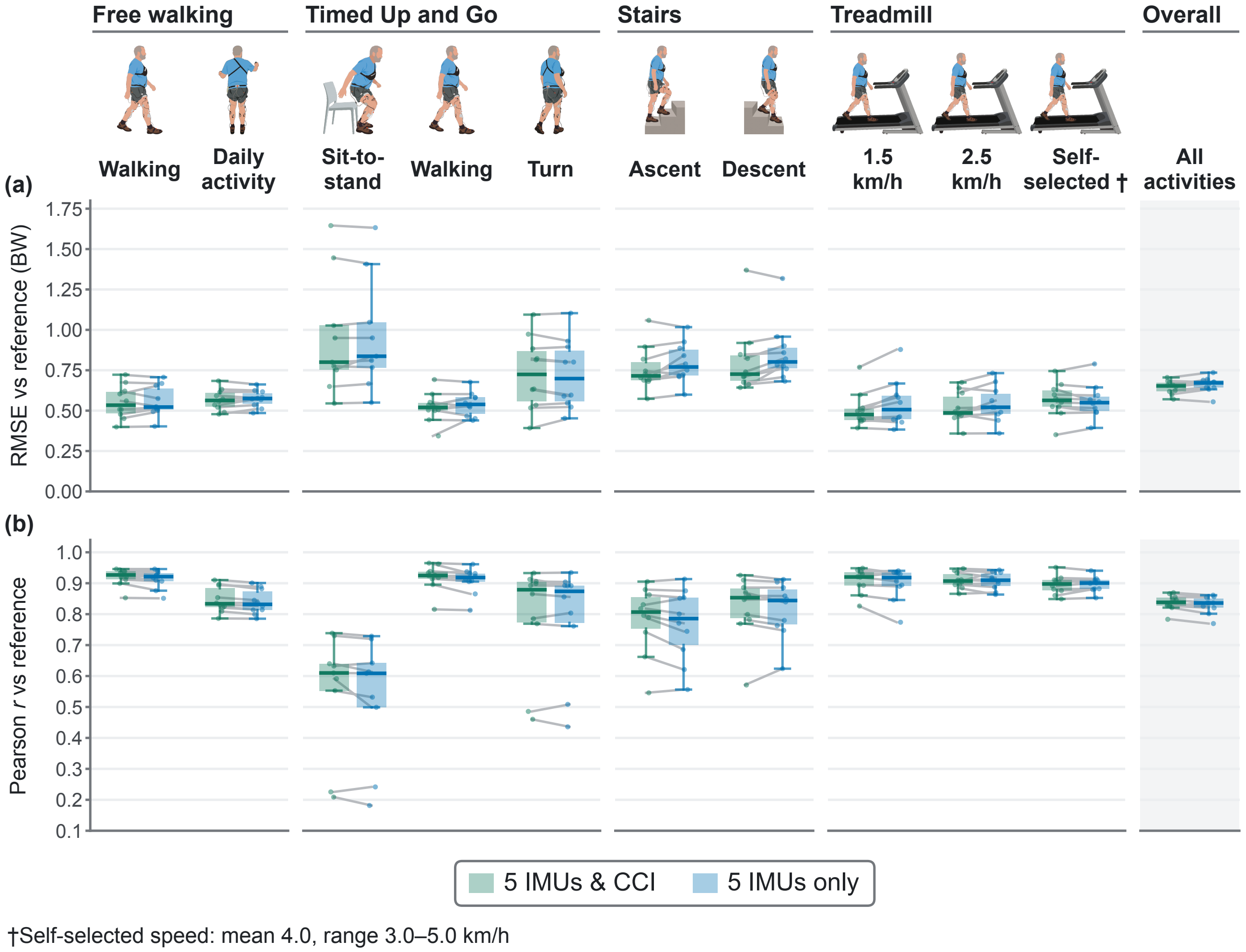


Fig. S4. Waveform agreement of the IMU-based knee contact force. (a) Root-mean-square error (RMSE, BW) and (b) Pearson correlation coefficient between the time-normalized knee contact force of the affected knee estimated from five IMUs and the reference, per activity and overall. Green: 5 IMUs & CCI; blue: 5 IMUs only. Both were computed per gait cycle (sit-to-stand, turn: per trial) and averaged per participant; boxes show the interquartile range (IQR) of the participant means with the median as a thick line, whiskers $1.5 \times$ IQR, dots individual participants, gray lines join a participant's two conditions. Overall: each participant's mean over all activities. 5 IMUs & CCI against 5 IMUs per activity: paired Wilcoxon signed-rank test, Holm-corrected over the 11 comparisons; no difference was significant at $p < 0.05$ (all adjusted $p \geq 0.06$).

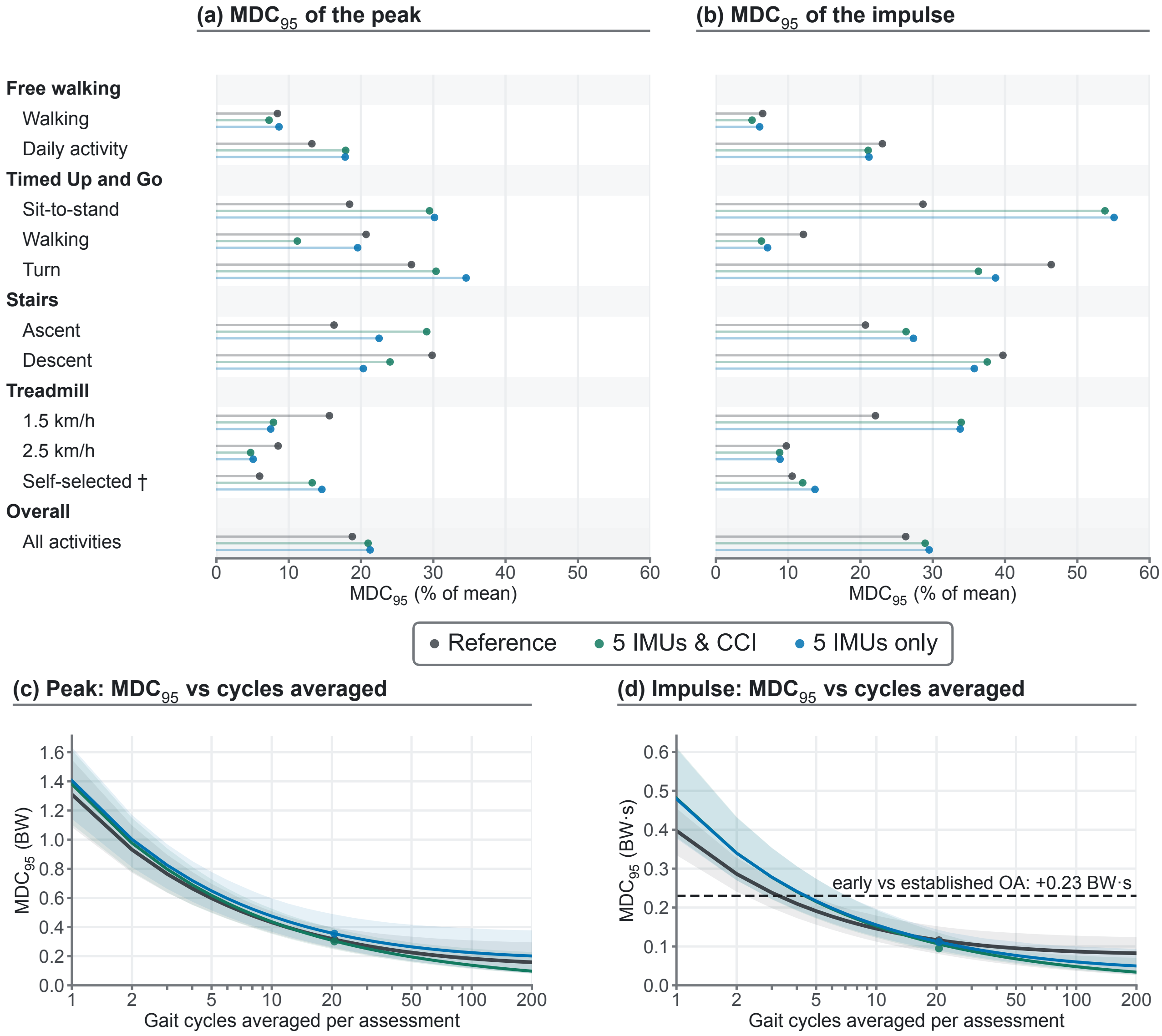


†Self-selected speed: mean 4.0, range 3.0–5.0 km/h

Fig. S5. Repeatability and minimal detectable change of the knee-load measures. (a) and (b) Minimal detectable change ($\mathrm{MDC}_{95} = 1.96 \times \sqrt{2} \times \mathrm{SEM}$, as % of the mean) of the peak knee contact force (a) and of the knee contact force impulse (b) of the affected knee, per activity (dot and stem: one value per condition), for the reference (gray), 5 IMUs & CCI (green) and 5 IMUs only (blue). SEM: standard error of measurement, the within-participant standard deviation of the trial means (repeated trials within one measurement session: 3 per activity, 2 per treadmill speed), so the values are a within-session lower bound. Overall: the within-participant variance of all activities, each relative to its mean, pooled by its degrees of freedom. (c) and (d) $\mathrm{MDC}_{95}$ of the peak (c) and impulse (d) in free walking as a function of the number of gait cycles averaged per assessment, from the variance components between trials and between cycles, with 95% bootstrap confidence bands over participants; dots: one trial as recorded (about 20 cycles). Impulse: force-time integral over stance (gait cycles) or over the phase. Dashed line in d: difference in the walking contact-force impulse over stance between established and early OA (0.23 BW·s), reported with a musculoskeletal model [20]; c has no such line because the walking peaks did not differ significantly between these stages [20].

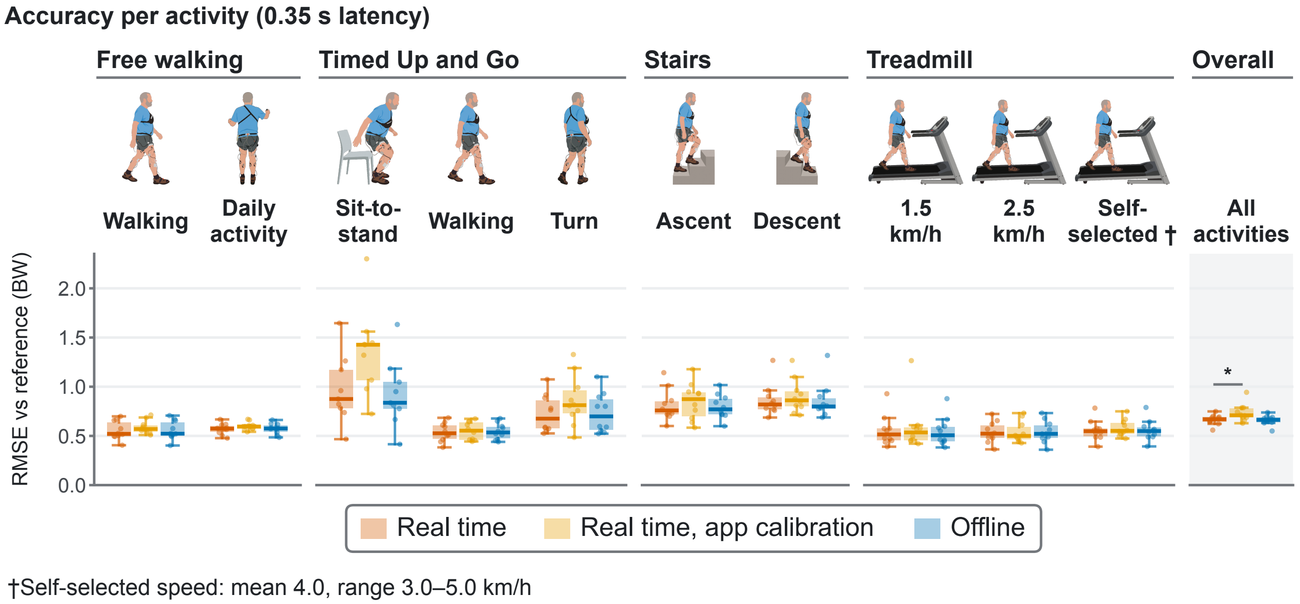


Fig. S6. Accuracy of the real-time estimate per activity (complements Fig. 6 of the main article). RMSE (BW) against the reference of the knee contact force of the affected knee estimated in real time with the offline calibration (vermilion) and the application's own calibration (amber), and of the offline estimate (blue), averaged per participant; boxes, interquartile range (IQR) with the median; whiskers, $1.5 \times$ IQR; dots, participants; asterisk, the only significant difference (application's against offline calibration over all activities; paired Wilcoxon signed-rank test, $W = 0$, $n = 10$, Holm-adjusted $p = 0.043$ over 22 tests).

For the walking impulse of the 5 IMUs estimate, the MDC was 0.05 BW·s (0.03–0.09) for 200 cycles; for comparison, the reference had an MDC of 0.12 BW·s for one trial and 0.08 BW·s for 200 cycles. For the peak, the MDC fell from 1.41 BW for one cycle to 0.36 BW for 20 cycles and 0.20 BW (0.08–0.38) for 200 cycles, against 0.16 BW (0.08–0.29) for the reference; the peak has no comparable threshold, because the walking peaks did not differ significantly between early and established OA (first peak 4.12 against 4.49 BW) [20]. The 200-cycle values rest on the between-trial variance, which three trials per participant in one session estimate imprecisely.

### S-IX Data and Code Availability

The data of this study are available from the corresponding author (a.castellaz@utwente.nl) upon reasonable request. They comprise, for all ten participants, the raw recordings (IMUs, force shoes and EMG), the scaled models, the inputs and outputs of the reference and IMU-based pipelines and of the RMR solver, the real-time replays, and the values behind the figures and tables of this article. The data are pseudonymized. The reference and IMU-based pipelines, the analysis scripts and the real-time application (LoaDSense; macOS and Windows) are available at `https://gitlab.utwente.nl/bss_development/bss_public/movement-science/loadsense` under a CC BY 4.0 license. The RMR solver is rmr-solver-py (Apache License 2.0).

### References


[1] S. L. Delp, F. C. Anderson, A. S. Arnold, P. Loan, A. Habib, C. T. John, E. Guendelman, and D. G. Thelen. OpenSim: Open-source software to create and analyze dynamic simulations of movement. *IEEE Trans. Biomed. Eng.*, 54(11): 1940–1950, November 2007. doi: 10.1109/TBME.2007.901024.

[2] A. Seth, J. L. Hicks, T. K. Uchida, A. Habib, C. L. Dembia, J. J. Dunne, C. F. Ong, M. S. DeMers, A. Rajagopal, M. Millard, S. R. Hamner, E. M. Arnold, J. R. Yong, S. K. Lakshmikanth, M. A. Sherman, J. P. Ku, and S. L. Delp. OpenSim: Simulating musculoskeletal dynamics and neuromuscular control to study human and animal movement. *PLoS Comput. Biol.*, 14(7), July 2018. doi: 10.1371/journal.pcbi.1006223. Art. no. e1006223.

[3] A. Rajagopal, C. L. Dembia, M. S. DeMers, D. D. Delp, J. L. Hicks, and S. L. Delp. Full-body musculoskeletal model for muscle-driven simulation of human gait. *IEEE Trans. Biomed. Eng.*, 63(10):2068–2079, October 2016. doi: 10.1109/TBME.2016.2586891.

[4] A. K. M. Lai, A. S. Arnold, and J. M. Wakeling. Why are antagonist muscles co-activated in my simulation? A musculoskeletal model for analysing human locomotor tasks. *Ann. Biomed. Eng.*, 45(12):2762–2774, December 2017. doi: 10.1007/s10439-017-1920-7.

[5] S. D. Uhlrich, R. W. Jackson, A. Seth, J. A. Kolesar, and S. L. Delp. Muscle coordination retraining inspired by musculoskeletal simulations reduces knee contact force. *Sci. Rep.*, 12(1), July 2022. doi: 10.1038/s41598-022-13386-9. Art. no. 9842.

[6] M. Hagen, D. S. Catelli, F. De Groote, J. Vanrenterghem, S. Verschueren, and D. Gupta. A musculoskeletal model with modified patellofemoral kinematics for improved patellar tendon force estimations across motions with a large range of knee flexion. *J. Biomech.*, 206, September 2026. doi: 10.1016/j.jbiomech.2026.113508. Art. no. 113508.

[7] P. H. Veltink, C. Liedtke, E. Droog, and H. van der Kooij. Ambulatory measurement of ground reaction forces. *IEEE Trans. Neural Syst. Rehabil. Eng.*, 13(3):423–427, September 2005. doi: 10.1109/TNSRE.2005.847359.

[8] H. M. Schepers, H. F. J. M. Koopman, and P. H. Veltink. Ambulatory assessment of ankle and foot dynamics. *IEEE Trans. Biomed. Eng.*, 54(5):895–902, May 2007. doi: 10.1109/TBME.2006.889769.

[9] E. Kristianslund, T. Krosshaug, and A. J. van den Bogert. Effect of low pass filtering on joint moments from inverse dynamics: Implications for injury prevention. *J. Biomech.*, 45(4):666–671, February 2012. doi: 10.1016/j.jbiomech.2011.12.011.

[10] R. Shiavi, C. Frigo, and A. Pedotti. Electromyographic signals during gait: Criteria for envelope filtering and number of strides. *Med. Biol. Eng. Comput.*, 36(2):171–178, March 1998. doi: 10.1007/BF02510739.

[11] A. Burden. How should we normalize electromyograms obtained from healthy participants? What we have learned from over 25 years of research. *J. Electromyogr. Kinesiol.*, 20(6):1023–1035, December 2010. doi: 10.1016/j.jelekin.2010.07.004.

[12] T. Seel, J. Raisch, and T. Schauer. IMU-based joint angle measurement for gait analysis. *Sensors*, 14(4):6891–6909, April 2014. doi: 10.3390/s140406891.

[13] M. Al Borno, J. O’Day, V. Ibarra, J. Dunne, A. Seth, A. Habib, C. Ong, J. Hicks, S. Uhlrich, and S. Delp. OpenSense: An open-source toolbox for inertial-measurement-unit-based measurement of lower extremity kinematics over long durations. *J. NeuroEng. Rehabil.*, 19(1), December 2022. doi: 10.1186/s12984-022-01001-x. Art. no. 22.

[14] D. A. Winter. *Biomechanics and Motor Control of Human Movement*. Wiley, Hoboken, NJ, USA, 4th edition, 2009. doi: 10.1002/9780470549148.

[15] C. Pizzolato, M. Reggiani, D. J. Saxby, E. Ceseracciu, L. Modenese, and D. G. Lloyd. Biofeedback for gait retraining based on real-time estimation of tibiofemoral joint contact forces. *IEEE Trans. Neural Syst. Rehabil. Eng.*, 25(9):1612–1621, September 2017. doi: 10.1109/TNSRE.2017.2683488.

[16] A. J. van den Bogert, T. Geijtenbeek, O. Even-Zohar, F. Steenbrink, and E. C. Hardin. A real-time system for biomechanical analysis of human movement and muscle function. *Med. Biol. Eng. Comput.*, 51(10):1069–1077, October 2013. doi: 10.1007/s11517-013-1076-z.

[17] G. Durandau, D. Farina, and M. Sartori. Robust real-time musculoskeletal modeling driven by electromyograms. *IEEE Trans. Biomed. Eng.*, 65(3):556–564, March 2018. doi: 10.1109/TBME.2017.2704085.

[18] Y. Han, X. Li, D. Shi, Y. Feng, X. Ding, and W. Zhang. A synergy-coherence integration method for real-time knee contact force estimation under multiple gait patterns. *IEEE J. Biomed. Health Inform.*, 2026. doi: 10.1109/JBHI.2026.3695311. Early access.

[19] P. Slade, A. Habib, J. L. Hicks, and S. L. Delp. An open-source and wearable system for measuring 3D human motion in real-time. *IEEE Trans. Biomed. Eng.*, 69(2):678–688, February 2022. doi: 10.1109/TBME.2021.3103201.

[20] S. Meireles, F. De Groote, N. D. Reeves, S. Verschueren, C. Maganaris, F. Luyten, and I. Jonkers. Knee contact forces are not altered in early knee osteoarthritis. *Gait Posture*, 45:115–120, March 2016. doi: 10.1016/j.gaitpost.2016.01.016.
